# Weekday of marriage: an overlooked health indicator

**DOI:** 10.64898/2026.12.06.26369784

**Authors:** Matthew Thomas Keys, Jacob Krabbe Pedersen, Angéline Galvin, Mary K. Wojczynski, Katrine Lawaetz Kristensen, Søren Netra, Kaare Christensen

**Affiliations:** Epidemiology, Biostatistics, and Biodemography, Department of Public Health, University of Southern Denmark, Odense, Denmark; The Danish Aging Research Center, Department of Public Health, University of Southern Denmark, Odense, Denmark; Division of Statistical Genomics, Department of Genetics, Washington University School of Medicine, St. Louis, Missouri, United States of America

**Keywords:** health, survival, longevity, marital status, weekday of marriage, epidemiology, demography, sociodemographic, socioeconomic, health indicator

## Abstract

Marital status has long been associated with a range of health outcomes, likely reflecting a combination of both selection and causal effects. In the present study, we explored the value of the weekday of marriage as a predictor of post-marital survival in Denmark. In a cohort of 1,981,357 married individuals, marrying on any day other than a Saturday was associated with increased mortality, with the largest effect observed for Mondays (HR = 1.48, 95% CI [1.44, 1.53]) and the smallest effect for Sundays (HR = 1.18, [1.14, 1.22]). Only minor attenuations were observed after adjusting for education and income, two established indicators of socioeconomic position. Lastly, we show that weekday of marriage continues to strongly predict survival across 50 years of follow-up. We conclude that weekday of marriage is an underexplored and yet easily measurable sociodemographic indicator of long-term survival, capable of capturing determinants of health that remain relevant across the adult life course. We hypothesise that these associations represent differences in not only socioeconomic position, but behavioural, relational and circumstantial factors as well. However, future research is needed to validate these potential mechanisms, as well as to explore the external validity of our findings across diverse populations.

## Introduction

Marital status has long been associated with a range of health outcomes and survival, likely reflecting a combination of both causal and selection effects.^1^ Whilst marriage itself can determine subsequent emotional, social, and economic resources, healthier people are also more likely to marry in the first place, as well as to stay married.^2–5^ This results in a complex interplay of mechanisms that produce heterogeneous associations between marital status and health, with better health in those who are married as opposed to unmarried on average.^6–8^ Given the strength of these associations and its ease of measurement, marital status has also been widely used as a sociodemographic indicator of health, often alongside the closely related indicators of socioeconomic position.^9–11^ Despite their conceptual differences, what these all have in common is that they directly or indirectly capture social conditions that influence human health. For this reason, such measures have broad utility in research aiming to understand the determinants of health disparities both within and across populations.^12–15^

An ongoing line of research in our group has focused on the multigenerational health and survival trajectories observed in longevity-enriched families in Denmark.^16–18^ By understanding the determinants of their successes in living healthfully for many years, such studies have been helpful in identifying factors associated with exceptionally positive health profiles. This represents a somewhat inverse approach within health science, which has most often focused on understanding the mechanisms affecting those considered to be at high risk for adverse outcomes.^19–22^ We recently and serendipitously observed that marriages within longevity-enriched families were more often occurring on Saturdays and less frequently on Mondays than would be expected in the general population (Section 1 of the Supplementary Materials). This surprising finding raised the potentially important, although admittedly far-fetched, question of whether weekday of marriage associates with survival within the wider general population as well.

In the present study, we used nationwide administrative register data in Denmark to test for evidence of such associations.^23^ We set out to examine the following specific hypotheses: First, is weekday of marriage associated with post-marital survival in the general population in Denmark? Second, does weekday of marriage explain variation in survival independently of disposable income and educational attainment, two commonly measured socioeconomic indicators of health? And third, do associations with weekday of marriage vary across follow-up and if so, how? This process revealed a surprising and as yet overlooked predictor of post-marital survival: weekday of marriage. We conclude by discussing what mechanistic insight this variable may be capturing about social conditions in the Danish population. This provides an early theoretical framework for how weekday of marriage may be interpreted as a new sociodemographic indicator of health, with various testable hypotheses to be explored in future research.

## Materials and methods

### Danish national registries

The foundation of the present study was the system of nationwide administrative registries in Denmark, facilitating the use of the entire Danish population as a cohort.^23^ The Civil Registration System (CRS) was used to determine status across follow-up, including death and emigration, as well as marital status, since 1968.^24^ Data on education history were obtained from the Population Education Register, with coverage exceeding 90% of the population.^25^ Education levels here were defined according to the 2011 International Standard Classification of Education with 8 ordinal education levels.^26^ These included primary (1), lower secondary (2), upper secondary (3), post-secondary non-tertiary (4), short-cycle tertiary education (5), bachelor’s or equivalent (6), master’s or equivalent (7), and doctoral or equivalent (8). Data on disposable income were obtained from the Danish Income and Tax Register since 1980.^27^ Disposable income is defined by Statistics Denmark as income (wages, business profit, pensions and other transfers) plus the rental value of one’s own home, minus taxes, interest expenses, and paid maintenance payments.

### Study design

We performed a retrospective cohort study to assess associations between weekday of marriage and post-marital survival in the general population in Denmark. Using the Civil Registration System, we identified all individuals born in Denmark in 1946 or later and obtained information on date of birth, sex, marital status, and vital status.^24^ Our study population was then restricted to all individuals who married at least once, with follow-up starting from the date of their first marriage observed in the data. In many workplaces and schools in Denmark, Saturday was actually a weekday prior to 1970. We therefore only included marriages since 1970 to ensure a contemporary interpretation of our findings. Figure S4 of the Supplementary Materials describes the loss of data in our study population due to each of the selection criterion.

To assess whether the weekday of marriage captured variation in survival independently of other commonly measured social indicators of health, we constructed covariates for disposable income and education attainment, two well-established socioeconomic indicators of health. Due to limitations in the completeness of these data over time for any given mode of measurement, we opted to measure these covariates in two ways: at time of marriage or at age 30. For individuals younger than 30 years at the end of follow-up, we used their most recently observed data. For individuals older than 30 in 1980, we used their earliest observed data.

### Statistical analyses

We studied the association between weekday of marriage and mortality using descriptive Kaplan-Meier survival curves and Cox regression models, with time since marriage as the underlying timescale. In both cases, the follow-up period started on the day of marriage, and ended at whichever came first out of death, emigration, December 16, 2021 or a maximum of 50 years of follow-up. In all Cox regression analyses, we stratified on sex, birth year, and year of marriage, ensuring that the estimates primarily reflected differences across individuals, and not secular trends in the background population captured by these variables. In the presence of confounding by such factors, the estimates associated with weekday of marriage may otherwise not carry a direct epidemiological interpretation.

We also provided additional Cox regression analyses adjusted for disposable income and highest attained education level. These were done to test whether weekday of marriage captured variation in survival independently of established and commonly available socioeconomic indicators of health. Education level was included as a 9-level factor variable according to the ISCED 2011 classification, including 8 education categories and one additional category for missing education. Disposable income was also employed as a factor variable, with all non-missing and non-negative incomes grouped into quintiles within strata of sex, birth year, and year of marriage; missing and negative incomes were included as two extra groups, resulting in 7 income factor levels in total.

We were also interested in assessing how the hazard ratios behaved over the long follow-up period included in our study, with a maximum of 50 years. To do this, we estimated Cox models with partitioned follow-up times (0-2, 3-5, 6-10, 11-20, 21-30, 31-40, and 41-50 years respectively). These analyses provide insight into how associations varied over time, and to what extent the overall associations were driven by effects in specific periods. It is important to note that these analyses can be affected by accumulation and depletion of susceptibility over long periods of follow-up, due to the hazard ratio being a measure of instantaneous risk.^28^ For example, increased hazards of death over time can result in result in a relative depletion of individuals susceptible for the outcome in that group, which then places downward pressure on future hazards in that group via selection. Whether this precludes a meaningful interpretation of such estimates depends on the direction of the estimated effects over time, which must be interpreted on a case-by-case basis.

Lastly, we performed a range of subgroup analyses to test for other types of heterogeneity, which are presented in the Supplementary Materials. First, we performed all analyses for men and women separately, defined as one’s legal sex recorded in the Danish National Registries. Second, we performed our main overall analyses stratified by age at marriage according to the following age brackets: 15-19, 20-24, 25-29, 30-34, 35-39, 40-44, 45+. Lastly, we refined our overall analyses to only include people where both parents were observed to be born in Denmark, to assess how the estimated associations changed when homogenising the study population further. The converse analysis was not appropriate due to contamination of this group by people with missing parental information who were not necessarily born outside of Denmark as well as unclear interpretations due to the cultural heterogeneity within such a group comprising immigrants from diverse countries, none of which could be analysed separately.

All data preprocessing and statistical analyses were performed in Stata version 19.^29^

### Ethical approval

For register-based studies, data are fully de-identified by Statistics Denmark. Written informed consent was obtained from all participants in the original in-person survey of longevity-enriched families in which familial linkage was initially established. However, no further informed consent beyond that obtained in the original survey was required for either the LEF or general population components of this register-based study. This study has been approved by The Regional Scientific Ethical Committees for Southern Denmark (S-VF-20030227), The Danish Data Protection Agency (J.nr. 2008-41-1753), and the University of Southern Denmark, Research & Innovation Organisation (J.nr. 10.635).

## Results

We identified a total of 1,981,357 individuals born after 1945 and who married for the first time on record between 1970-2021, thereby eligible for inclusion in our study (see Figure S2 of the Supplementary Materials for a flow chart). Table 1 provides baseline descriptives of this cohort. Here, 49.6% of individuals were men, the median birth year was 1964 (IQR: 1955 to 1974), and the median age at marriage was 28.1 years (IQR: 24.4 to 32.3 years). Figure 2 provides a more detailed visual description of the distribution of age at marriage in this general population cohort. Stratified by weekday of marriage, there were modest differences in age at marriage and year of marriage. For example, we observed a median year of 2000 for Monday marriages, and a median year of 1993 for Saturday marriages. Furthermore, modest differences were observed in age at marriage, with the youngest on Saturday and Sunday (median 27.7 and 27.5 years) and the oldest on weekdays (ranging from 29.5 to 29.9). In terms of socioeconomic differences (education and income), modest differences were observed across the days of the week, but with no consistent pattern in terms of more versus less popular days.

**Table 1.**
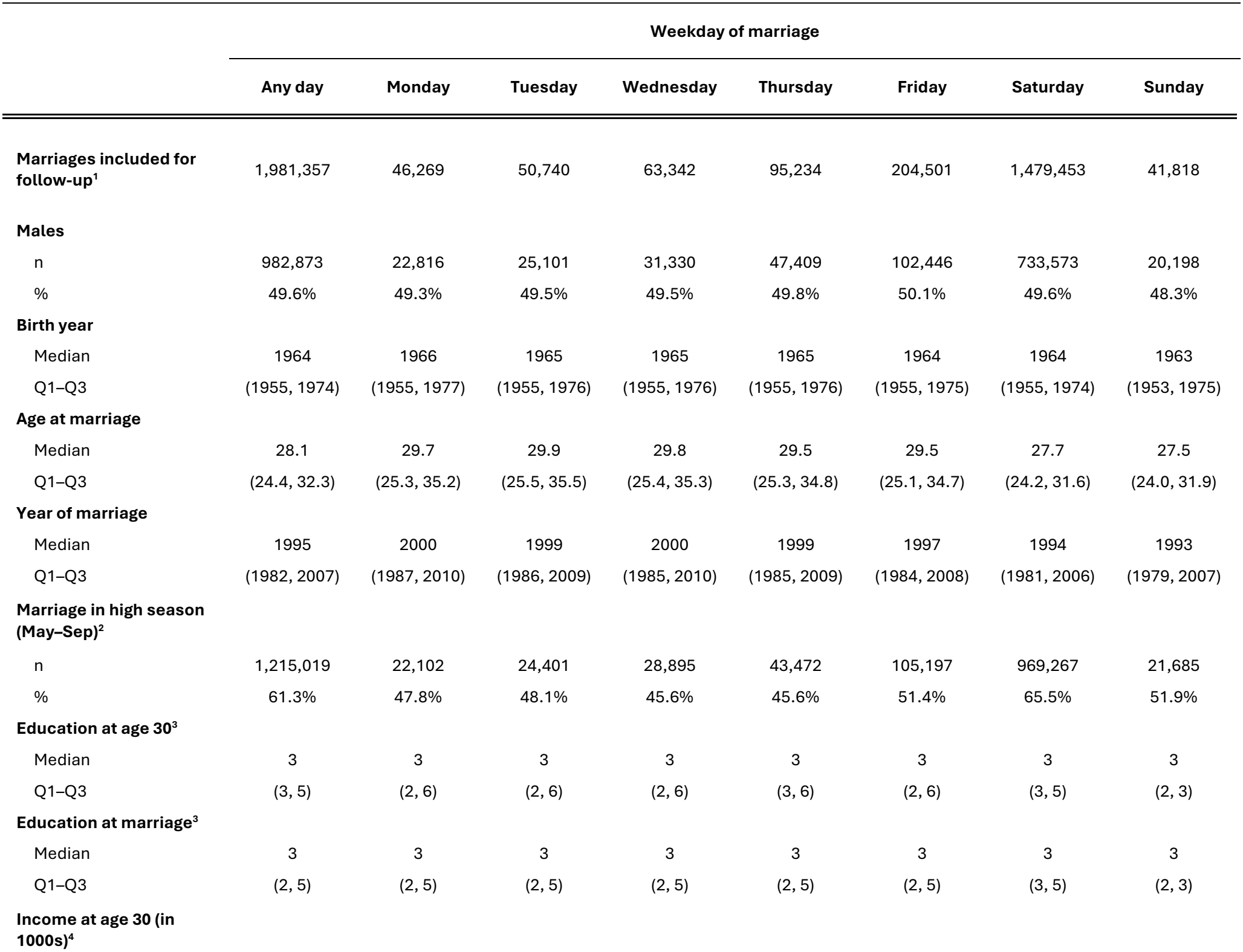
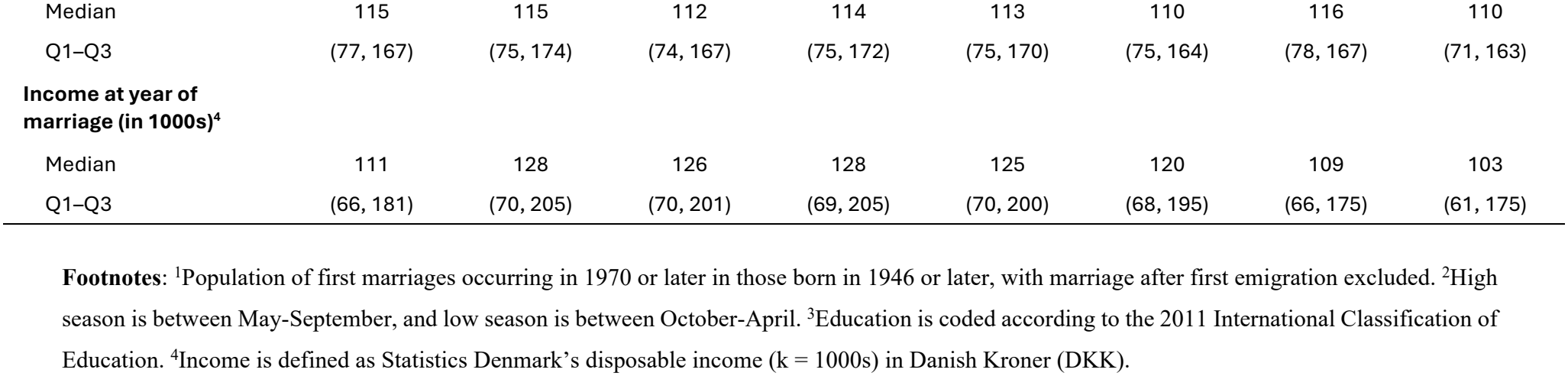
Baseline descriptives of the study cohort of married individuals in Denmark by weekday of marriage.

|  | **Weekday of marriage** |  |  |  |  |  |  |  |
|  | **Any day** | **Monday** | **Tuesday** | **Wednesday** | **Thursday** | **Friday** | **Saturday** | **Sunday** |
|---|---|---|---|---|---|---|---|---|
| **Marriages included for follow-up<sup>1</sup>** | 1,981,357 | 46,269 | 50,740 | 63,342 | 95,234 | 204,501 | 1,479,453 | 41,818 |
| **Males** |  |  |  |  |  |  |  |  |
| n | 982,873 | 22,816 | 25,101 | 31,330 | 47,409 | 102,446 | 733,573 | 20,198 |
| % | 49.6% | 49.3% | 49.5% | 49.5% | 49.8% | 50.1% | 49.6% | 48.3% |
| **Birth year** |  |  |  |  |  |  |  |  |
| Median | 1964 | 1966 | 1965 | 1965 | 1965 | 1964 | 1964 | 1963 |
| Q1–Q3 | (1955, 1974) | (1955, 1977) | (1955, 1976) | (1955, 1976) | (1955, 1976) | (1955, 1975) | (1955, 1974) | (1953, 1975) |
| **Age at marriage** |  |  |  |  |  |  |  |  |
| Median | 28.1 | 29.7 | 29.9 | 29.8 | 29.5 | 29.5 | 27.7 | 27.5 |
| Q1–Q3 | (24.4, 32.3) | (25.3, 35.2) | (25.5, 35.5) | (25.4, 35.3) | (25.3, 34.8) | (25.1, 34.7) | (24.2, 31.6) | (24.0, 31.9) |
| **Year of marriage** |  |  |  |  |  |  |  |  |
| Median | 1995 | 2000 | 1999 | 2000 | 1999 | 1997 | 1994 | 1993 |
| Q1–Q3 | (1982, 2007) | (1987, 2010) | (1986, 2009) | (1985, 2010) | (1985, 2009) | (1984, 2008) | (1981, 2006) | (1979, 2007) |
| **Marriage in high season (May–Sep)<sup>2</sup>** |  |  |  |  |  |  |  |  |
| n | 1,215,019 | 22,102 | 24,401 | 28,895 | 43,472 | 105,197 | 969,267 | 21,685 |
| % | 61.3% | 47.8% | 48.1% | 45.6% | 45.6% | 51.4% | 65.5% | 51.9% |
| **Education at age 30<sup>3</sup>** |  |  |  |  |  |  |  |  |
| Median | 3 | 3 | 3 | 3 | 3 | 3 | 3 | 3 |
| Q1–Q3 | (3, 5) | (2, 6) | (2, 6) | (2, 6) | (3, 6) | (2, 6) | (3, 5) | (2, 3) |
| **Education at marriage<sup>3</sup>** |  |  |  |  |  |  |  |  |
| Median | 3 | 3 | 3 | 3 | 3 | 3 | 3 | 3 |
| Q1–Q3 | (2, 5) | (2, 5) | (2, 5) | (2, 5) | (2, 5) | (2, 5) | (3, 5) | (2, 3) |
| **Income at age 30 (in 1000s)<sup>4</sup>** |  |  |  |  |  |  |  |  |
| Median | 115 | 115 | 112 | 114 | 113 | 110 | 116 | 110 |
| Q1–Q3 | (77, 167) | (75, 174) | (74, 167) | (75, 172) | (75, 170) | (75, 164) | (78, 167) | (71, 163) |
| **Income at year of marriage (in 1000s)<sup>4</sup>** |  |  |  |  |  |  |  |  |
| Median | 111 | 128 | 126 | 128 | 125 | 120 | 109 | 103 |
| Q1–Q3 | (66, 181) | (70, 205) | (70, 201) | (69, 205) | (70, 200) | (68, 195) | (66, 175) | (61, 175) |

**Footnotes**: <sup>1</sup>Population of first marriages occurring in 1970 or later in those born in 1946 or later, with marriage after first emigration excluded. <sup>2</sup>High season is between May-September, and low season is between October-April. <sup>3</sup>Education is coded according to the 2011 International Classification of Education. <sup>4</sup>Income is defined as Statistics Denmark’s disposable income (k = 1000s) in Danish Kroner (DKK).

Table 2 describes survival follow-up for the same cohort. The median ages at the start and end of follow-up were 28.1 and 55.4 years respectively, providing a median length of follow-up of 24.3 years. During a total follow-up period of 49,102,307 person-years, 135,834 deaths occurred, with a crude mortality rate of 27.7 deaths per 10,000 person-years. Stratified by weekday, the highest crude mortality rate was observed for individuals married on Mondays (39.8) and the lowest for individuals married on Saturdays (25.4). However, the raw data in tables 1 and 2 are unadjusted for sex, year of marriage, and or age at marriage, and thus interpreting differences in outcomes or covariates here may be confounded by modest differences in secular trends associated with these factors.

**Table 2.**
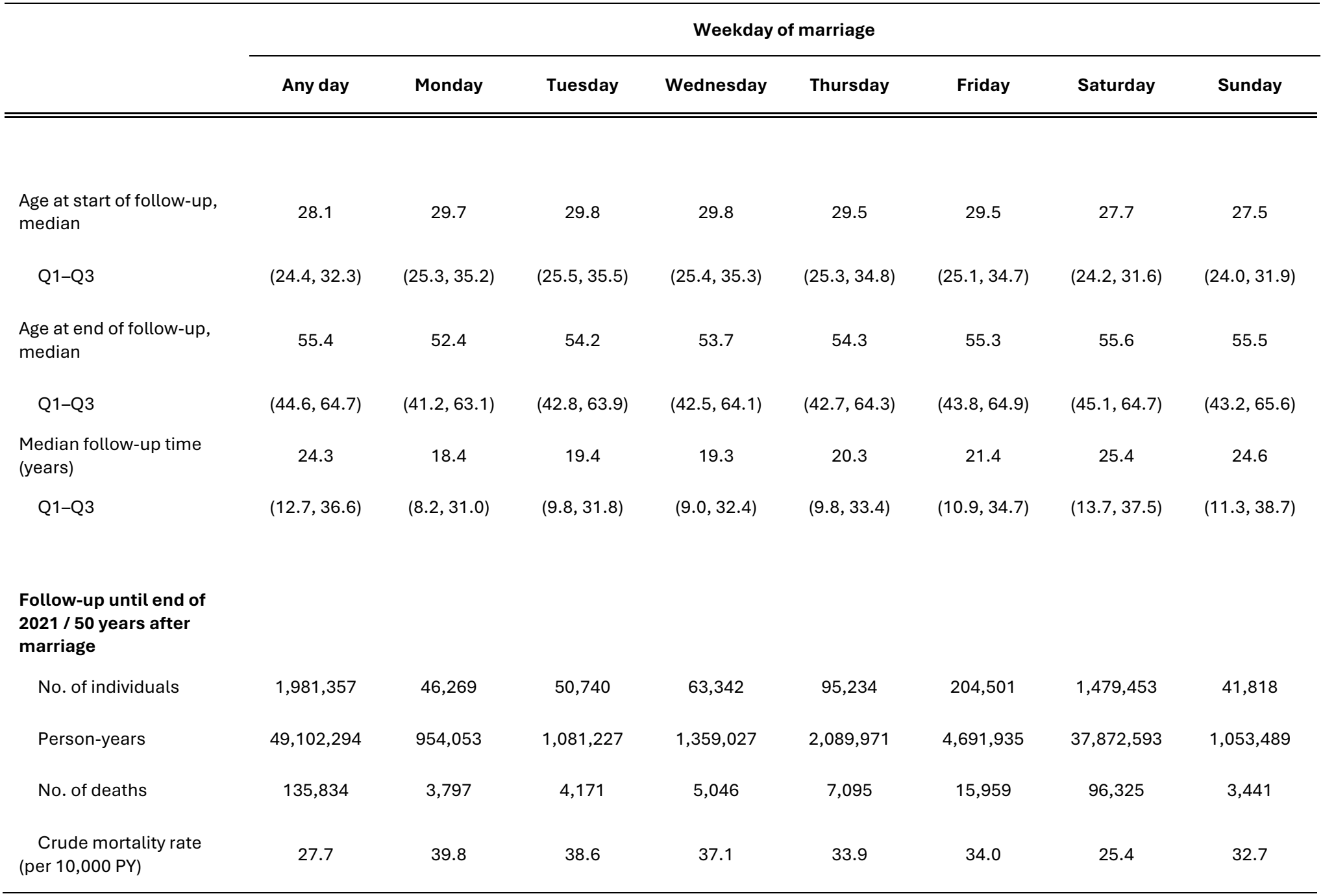
Description of study cohort follow-up by weekday of marriage.

Figure 3 presents Kaplan Meier estimates of cumulative mortality by weekday of marriage. Here we focus on the two weekdays of marriage associated with the lowest and highest survival: Monday and Saturday respectively. The proportions of individuals who were deceased 10 years after marriage were 1.9% and 0.7% for Monday and Saturday respectively (absolute difference, 1.2% 95% CI 1.1% to 1.4%). At 30 years since marriage, these numbers were 9.4% and 5.1% respectively (absolute difference of 4.2%, 95% CI 3.8% to 4.6%). At 50 years, these numbers were 30.8% and 21.5% respectively (absolute difference of 9.3%, 95% CI 8.1% to 10.5%). Cumulative mortality for all days of the week and absolute differences for all days compared to Saturday, both with 95% CIs, can be found in Tables S6 and S7 of the Supplementary Materials.

**Figure 3.**
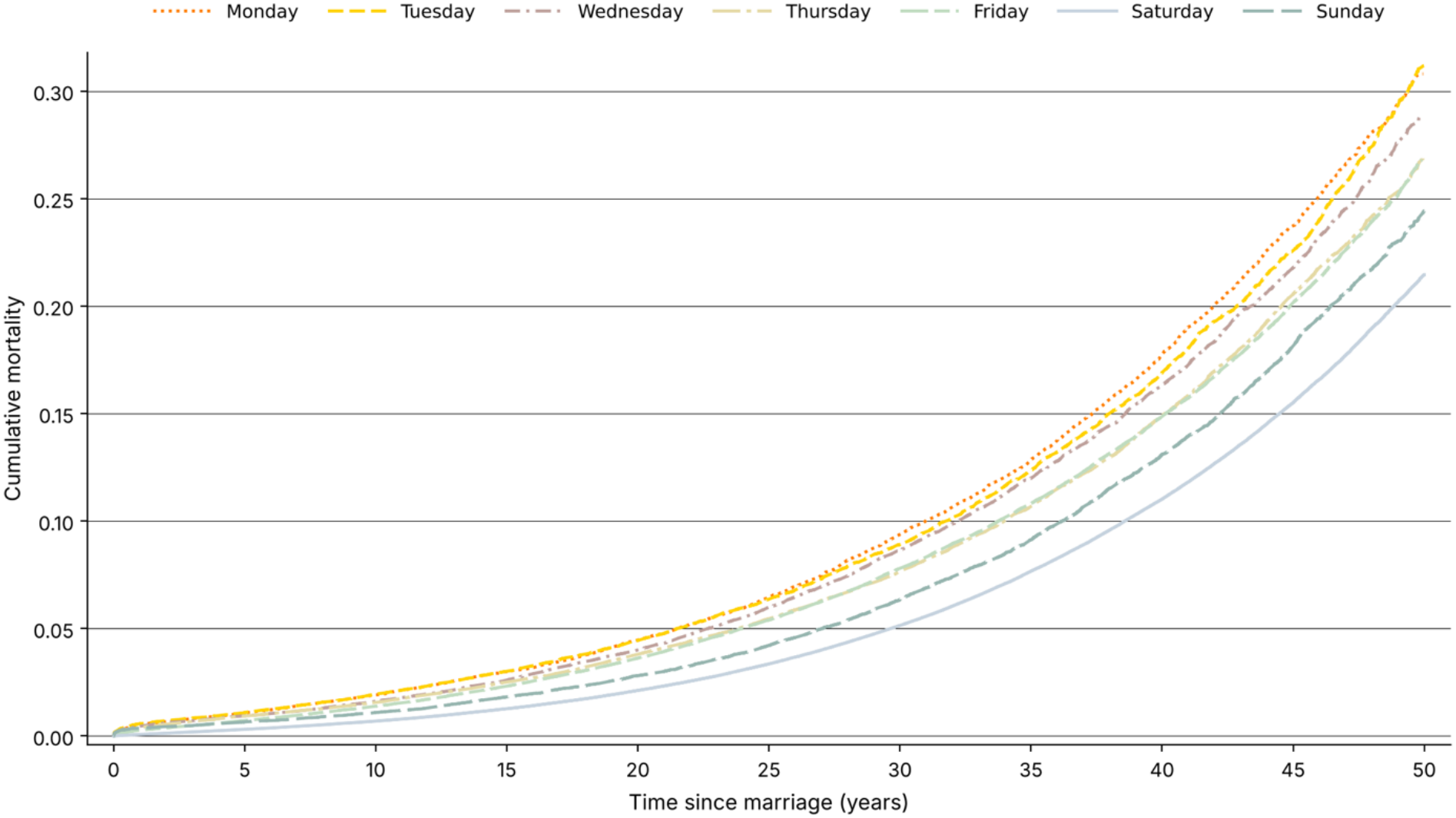
Kaplan Meier estimates of cumulative mortality by weekday of marriage across 50 years of follow-up, with time since marriage as the underlying time scale

Figure 4 describes hazard ratios (HRs) from three Cox proportional hazard regression models: 1) baseline with stratification on sex, birth year and year of marriage, 2) baseline stratification plus additional adjustment for income and education at age 30, and 3) baseline stratification plus additional adjustment for income and education at time of marriage. Starting with the baseline analyses, all other weekdays of marriage were associated with a higher hazards of mortality compared to Saturday with HRs of: 1.18 (95% CI 1.14 to 1.22) for Sunday; 1.24 (95% CI 1.22 to 1.26) for Friday; 1.25 (95% CI 1.22 to 1.28) for Thursday; 1.35 (95% CI 1.31 to 1.38) for Wednesday; 1.42 (95% CI 1.37 to 1.46) for Tuesday; and 1.48 (95% CI 1.44 to 1.53) for Monday. When adjusting for socioeconomic factors at age 30, all other days of the week were similarly associated with a higher mortality with HRs of: 1.13 (95% CI 1.09 to 1.17) for Sunday; 1.20 (95% CI 1.18 to 1.22) for Friday; 1.21 (95% CI 1.18 to 1.24) for Thursday; 1.30 (95% CI 1.26 to 1.34) for Wednesday; 1.36 (95% CI 1.32 to 1.40) for Tuesday; and 1.42 (95% CI 1.37 to 1.46) for Monday. Similar findings can be seen for socioeconomic covariates measured at time of marriage. Thus only minor attenuations in our estimates were observed after adjustment for these established socioeconomic indicators of health. The full set of estimates for these analyses can be found in table S8 of the Supplementary Materials.

**Figure 4.**
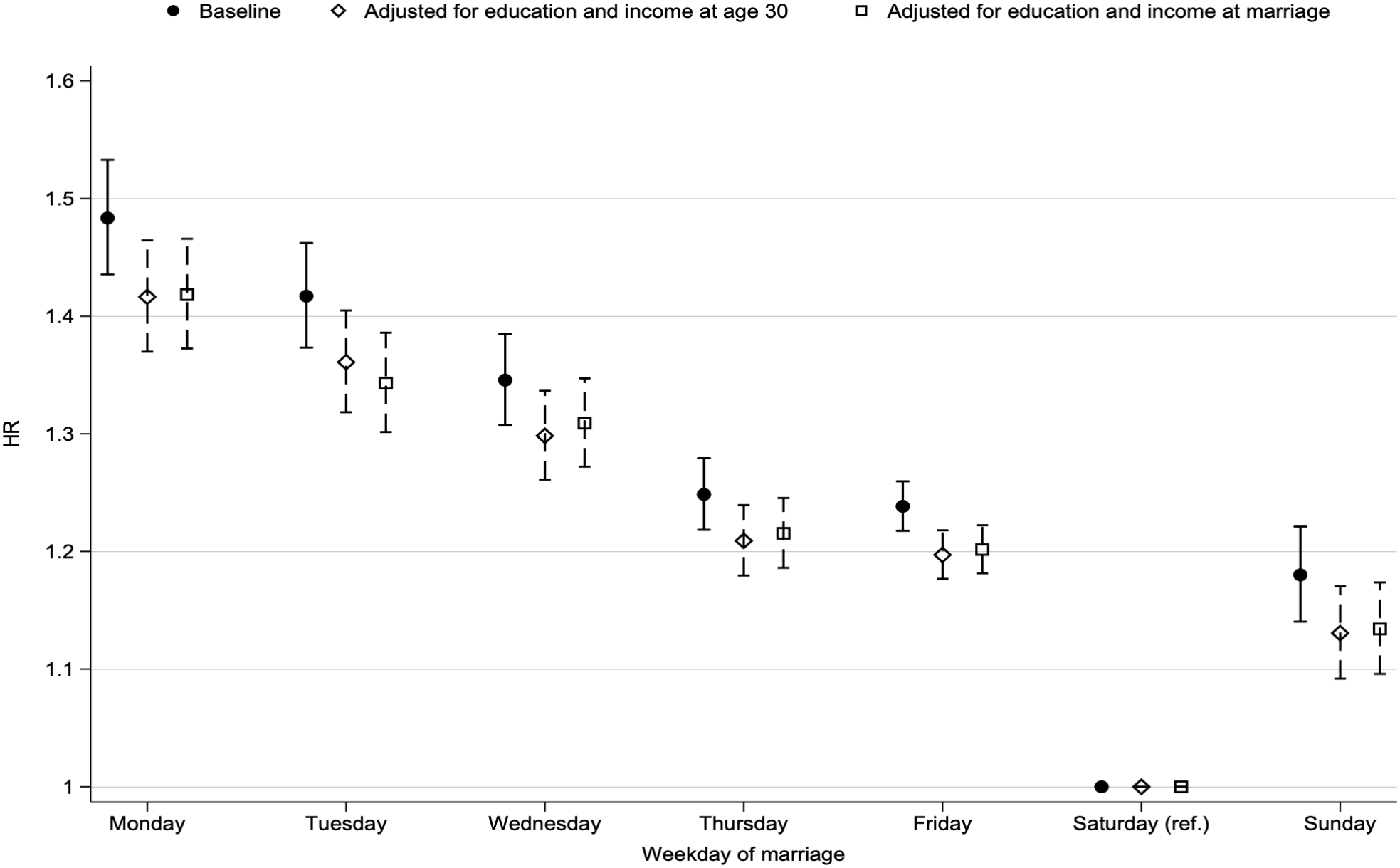
Hazard ratios describing associations between mortality and weekday of marriage, with and without adjustment for socioeconomic factors

Figure 5 describes hazard ratios from Cox proportional hazard regression models by partitioned by period of follow-up. These analyses reveal a time-varying effect of the hazard ratios over time. In particular, the increased hazard of mortality when marrying on a day other than Saturday was much stronger in the first two years of follow-up. Furthermore, Monday being the worst weekday of marriage in terms of subsequent survival was also strongly attenuated in the first 5 years of follow-up. Rather, several other days presented with similarly elevated risks, including Tuesday and Sunday. Additionally, it appears that the overall estimates were not driven by the effects in the first 2 to 5 years given that effects in subsequent periods were similar to the overall estimate. Lastly, we show that increased hazards of death are observed for up to 50 years after marriage, suggesting that this variable captures differences that are durable over long periods of time. Importantly, this inference is also robust to statistical behaviour of the hazard ratio. Since increased hazards are observed in every time period, this would serve to create a relative depletion of susceptibility in the high-risk weekday groups, and ultimately place downward pressure on hazard ratios over time. The fact that positive associations remain in late follow-up suggests that the underlying associations were sufficiently strong to outweigh the selection effects induced by the hazard ratio. The full set of estimates for these analyses can be found in table S9 of the Supplementary Materials.

**Figure 5.**
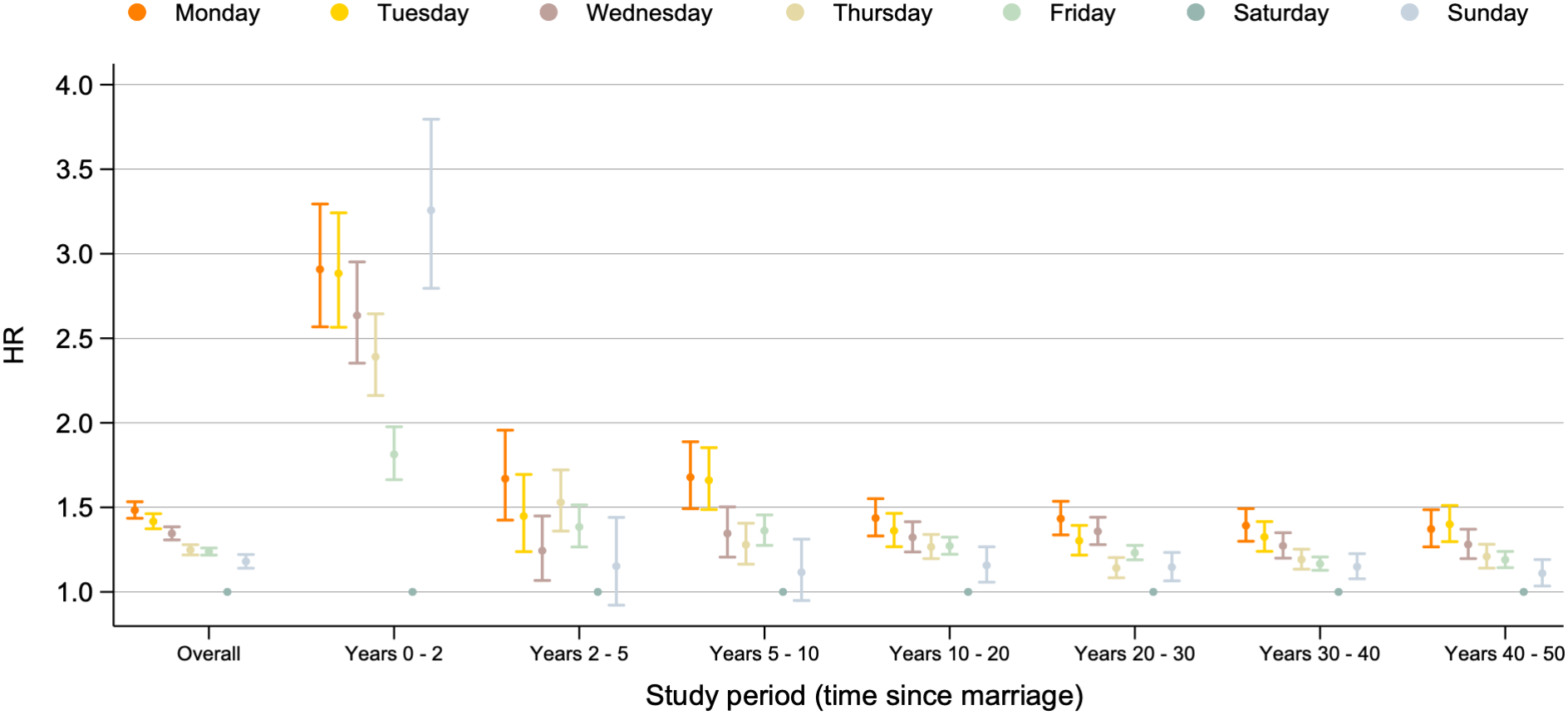
Hazard ratios describing associations between mortality and weekday of marriage, by partitioned durations of follow-up

In terms of other subgroup analyses, we found little evidence for effect heterogeneity across basic demographic characteristics. Associations were generally similar in men and women alike, both in terms of hierarchy of weekday effects as well as magnitude. For example, the hazard ratio for marrying on a Monday relative to a Saturday was 1.49 (95% CI 1.43 to 1.56) for men and 1.47 (95% CI 1.40 to 1.55) for women. The only exception was Thursday was slightly better than Friday in men, but not in women or when analysed combined. When assessing the overall effect by discrete categorisations of age at marriage, we observed similar hierarchy of effects with Monday and other early weekdays being associated with the highest mortality compared to Saturday in those marrying before age 40. However, in those aged 40+, Sunday marriages also appeared to be particularly disadvantageous. Lastly, we observed negligible differences in our estimates when homogenising the study population to only include those with both parents known to be born in Denmark (e.g. for Monday: HR = 1.50, 95% CI 1.43 to 1.58). Full reporting on these analyses and their corresponding descriptive data can be found in items S10 through S21 of the Supplementary Materials.

## Discussion

In the present study we followed up on a serendipitous observation that marriages within longevity-enriched families in Denmark occurred more often on Saturdays and less frequently on Mondays than would be expected in the wider population. This finding led to the admittedly far-fetched hypothesis that weekday of marriage may be associated with survival within the general population as well. Using data on marriages in Denmark since 1970, we found that marrying on any day other than a Saturday was associated with significantly increased mortality, with the largest overall effect observed on Mondays and the smallest effect on Sundays. Marriage itself has long been widely associated with a range of health outcomes across many contexts.^6,8^ However, to the best of our knowledge, our findings represent the first evidence that the weekday of marriage captures significant heterogeneities within this well-established association, and functions as a more granular indicator of future health and survival. As with other social indicators of health, it is important to understand the potential mechanisms underlying their associations, in order to help facilitate interpretable insight from their use in research.^9,10^ This raises the important question of how weekday of marriage may be interpreted as a new sociodemographic indicator of health.

Whilst associations between marital status and health are thought to capture both selection and causal effects, the same cannot be said for weekday of marriage, which is likely better explained by selection alone. The most obvious mechanism perhaps relates to affordability: weekdays and in particular Mondays may be selected for economic reasons with associated costs (e.g. venue, catering, other services) typically being lower on such days. In this case, weekday of marriage could be viewed an indicator of financial resources, specifically income and wealth. Indeed, a wide body of research has shown that these dimensions of socioeconomic status strongly associate with health and survival.^30–32^ However, in the present study, the estimated associations between weekday of marriage with survival were robust to controlling for both education length and income, with only modest attenuations observed. This suggests that the effect of weekday of marriage may be capturing other, less familiar determinants of health not necessarily correlated with these established indicators of socioeconomic position.

In terms of other perspectives, marrying on an in-demand day such as a Saturday may be identifying conscientious long-term planners, as such days typically require reservation further ahead of time. Getting married on a Saturday may also be indicative of having a larger social network, as a weekday marriage would be easier to arrange if there are no or few guests. Indeed, conscientiousness and having rich social networks are factors that have both been widely associated with positive health and survival outcomes in population-based epidemiological studies.^33–40^ In the other direction, weekday marriages may be more likely to arise in the cases of sudden onset or deterioration of serious illness, or unplanned pregnancy, both of which may motivate planning a wedding at shorter notice and are also often associated with an increased risk for adverse subsequent health outcomes in both partners.^41–43^ Thus the association between weekday of marriage and survival may also be indirectly capturing differences in personality and behaviour, couple dynamics and health, and life circumstances more generally.

Our descriptive data provide early empirical support for some of these mechanisms, although indirect. First, hazard ratios by increasing length of follow-up illustrated that our main time-averaged estimates were not representative of what was happening over time. Instead, a time-varying effect was observed. We found that the relatively increased risk of mortality when marrying on a day other than Saturday was substantially stronger earlier in follow-up, particularly during the first two years. At the same time, excluding early follow-up from our full duration analyses only modestly attenuated the overall effect, suggesting that it was not disproportionately influenced by this early period. Lastly, we found that the gradient placing Monday as the worst weekday of marriage in terms of subsequent survival was strongly attenuated in the first two to five years of follow-up. Instead, multiple other days were associated with similarly elevated risks (e.g. Tuesday and Sunday in the first two years). Lastly, our data show that weekday of marriage associates with survival even up to 50 years after marriage, suggesting that this one-time measurement captures durable determinants of health that remain relevant across the life-course.

A greater effect in early follow-up is compatible with time-sensitive marriages requiring organisation at shorter notice, and these circumstances being associated with higher mortality. The more uniformly increased risks for several days compared to Saturday in early follow-up may also be informative: in urgent marriages, the urgency itself may triumph over cost, hence associations do not lean heavily in the direction of cheaper days. Longer term, differential associations across each weekday of marriage may then be driven by the remaining mechanisms relating to personality and behaviour, couple dynamics, and socioeconomic resources. However, our discussions on several of these mechanisms are currently speculative and not directly addressed in the current study, and so are designed to provide hypotheses for future research to test. Such investigations will require new data on social networks, personality traits, reasons for marrying, couple dynamics, history of social adversity, and health, as well as careful considerations regarding the plausibility and validity of estimated causal relationships.

Our study had several important limitations not yet mentioned elsewhere. First, patterns in weekday of marriage are likely to be highly context-specific, and the findings of our study within Denmark may have limited external validity in other cultures, particularly those outside of Western Europe. Furthermore, it is unclear whether such associations vary across ethnic and religious groups even within Denmark. Whilst we showed that our findings modestly intensified after filtering on people with both parents born in Denmark, the converse analyses were not feasible due to limitations of existing data, although this will be an important avenue for future research. Another important limitation pertains to the measurements of our socioeconomic covariates for income and education based on national registries. Whilst virtually complete in their coverage, they are likely subject to various degrees of measurement error, and this can affect in complex ways the interpretation of statistical analyses adjusting for these factors.^44^

## Conclusion

Sociodemographic and socioeconomic indicators capture social conditions that influence health in human populations and have important utility in social science research. Here, we have shown that weekday of marriage strongly associates with post-marital survival across 50 years of follow-up amongst married individuals in Denmark, highlighting its potential as a more granular and informative indicator than marital status alone. We therefore suggest that weekday of marriage represents a previously overlooked yet easily measurable sociodemographic indicator of health and long-term survival, capable of capturing durable determinants of health that remain relevant across the adult life course. Importantly, these determinants appear to be largely distinct from those captured by educational attainment and income, two established socioeconomic indicators of health. For this reason, we suggest that the associations are likely driven by complex selection processes encompassing differences in not only socioeconomic position, but behavioural, relational and circumstantial factors as well. Whilst our study presents weekday of marriage as a novel sociodemographic indicator of health, future research is needed to empirically validate the specific pathways driving the associations, delineate their relative contributions, and assess external validity across diverse populations.

## Contributions

KC conceived the study idea. JKP, MTK, KC, SN and MW designed the study. JKP pre-processed the data and performed the statistical analyses. MTK and KC supervised the data preprocessing and statistical analyses. MTK and KC wrote the manuscript. All authors contributed intellectual content across several iterations of the manuscript. All authors approved the final manuscript.

## Transparency

MTK, JKP and KC (the manuscript’s guarantors) affirm that the manuscript is an honest, accurate, and transparent account of the study being reported.

## Data availability

The register data used in this study were obtained on a per-project basis in liaison with government agencies in Denmark (Statistics Denmark and the Danish Health Data Authority) and there are strict restrictions on its use and sharing, due to privacy and confidentiality regulations. The data is accessed remotely on a secure server and cannot be shared or deposited in a public database, and exporting of summary data is only permitted for use in a scientific project for which access was specifically granted. Access to Danish registry data can be obtained by application through Statistics Denmark (Danmarks Statistik, https://www.dst.dk/en/TilSalg/data-til-forskning) and the Danish Health Data authority (Sundhedsdatastyrelsen, https://sundhedsdatastyrelsen.dk/data-og-registre). Only researchers affiliated with a Danish institution authorised by Statistics Denmark can obtain access to register data.

## AI statement

Opus 5.5 by Anthropic assisted in screening relevant literature as well as formatting tables and figures, but not in conceiving the study idea, designing the study, preprocessing or analysing the data, interpreting the findings, or writing the manuscript.

