## Supplementary materials for "Weekday of marriage: an overlooked health indicator"

*Correspondence to: Matthew Thomas Keys (mkeys@health.sdu.dk), Kaare Christensen (kchristensen@health.sdu.dk)

### Contents



#### 1. Findings on longevity-enriched families

- ***Figure S1.*** Cohort structure of Danish Longevity-Enriched Families
- ***Table S2.*** Distributions of weekday of marriage in longevity-enriched families and general population matched controls, with relative risk
- ***Figure S3***. Distributions of weekday of marriage in longevity-enriched families and general population matched controls

#### 2. Additional materials for main analyses

- ***Figure S4.*** Flow chart for derivation of study population from the general population in Denmark
- ***Table S5.*** Table of follow-up descriptives, stratified by cumulative follow-up periods (extension of Table 2)
- ***Table S6.*** Cumulative mortality for each day of the week at ten year intervals (corresponding to Figure 3)
- ***Table S7.*** Absolute differences in cumulative mortality for each day of week relative to Saturday at 10 year intervals (corresponding to Figure 3)
- ***Table S8.*** Table of hazard ratios from Cox proportional hazard regression models with and without adjustment for socioeconomic factors (corresponding to Figure 4)
- ***Table S9.*** Table of hazard ratios from Cox proportional hazard regression models by period of follow-up (corresponding to Figure 5)

#### 3. Subgroup analyses

- ***Table S10.*** Table of baseline descriptives for men, stratified by weekday of marriage
- ***Table S11.*** Table of baseline descriptives for women, stratified by weekday of marriage
- ***Table S12.*** Table of follow-up descriptives for men, stratified by weekday of marriage
- ***Table S13.*** Table of follow-up descriptives for women, stratified by weekday of marriage
- ***Figure S14.*** Kaplan Meier cumulative survival for men, stratified by weekday of marriage
- ***Figure S15.*** Kaplan Meier cumulative survival for women, stratified by weekday of marriage
- ***Table S16.*** Table of hazard ratios from Cox proportional hazard regression models with and without adjustment for socioeconomic factors for men
- ***Table S17.*** Table of hazard ratios from Cox proportional hazard regression models with and without adjustment for socioeconomic factors for women
- ***Table S18.*** Table of hazard ratios from Cox proportional hazard regression models by period of follow-up for men

- ***Table S19.*** Table of hazard ratios from Cox proportional hazard regression models by period of follow-up for women
- ***Table S20.*** Table of hazard ratios from Cox proportional hazard regression models, stratified by age bracket at time of marriage
- ***Table S21.*** Table of hazard ratios from Cox proportional hazard regression models for people where both parents are observed to be born in Denmark

### 1. Findings on longevity-enriched families

We recently demonstrated marked health and survival advantages of spouses marrying into longevity-enriched families in Denmark compared to matched married controls from the general population. In the present study, we conducted an exploratory analysis of basic demographic characteristics of these spouses when they marry into these families. We found that marriages in longevity-enriched families occurred more often on Saturdays and less often on Mondays than would be expected compared to the general population. This surprising finding raised the potentially important, although admittedly far-fetched, question of whether weekday of marriage predicts survival within the wider general population as well. The methods and results of these analyses are described below.

In summary, we identified a cohort of Danish LEFs longevity-enriched sibships via registers and church books, where 99.5% of the families had at least two siblings surviving 90 years or above. Through the CRS, we were able to identify the spouses of both the offspring and grandchildren of these longevity-enriched sibships. In total, we identified 4470 first spouses of offspring of longevity-enriched sibships and 6139 first spouses of grandchildren of longevity-enriched sibships. In this study, we included a total of 8,181 spouses of offspring and grandchildren due to restrictions including only those born after 1946 and married in 1970 or later (see Figure S1). Saturday was, in many workplaces and schools in Denmark, a weekday prior to 1970. Thus earlier marriages were excluded in order to ensure a contemporary interpretation of our analyses.

Spouses within this cohort were used as index individuals to study the demographic characteristics of marriages occurring in longevity-enriched families. These were matched at a 1:4 ratio to married controls on sex, birth year, and year of first marriage, to facilitate comparisons with the general population. We then compared the weekday of marriage between LEFs and matched controls using the chi-squared test for contingency tables. Furthermore, we compared the proportions of weddings on each day between LEFs and matched controls via relative risks (RRs), as well as the proportion of weddings not on Saturday as a broader group.

Table S2 and Figure S3 describes the distribution of weekday of marriage in longevity-enriched families compared to the general population. The distribution of weekday of marriage differed significantly between LEFs and controls. In both LEFs and matched controls, Saturday was clearly the most common day of the week to be married. However, this pattern was most pronounced in LEFs where 23% did not marry on a Saturday compared to 27% in controls (relative risk 0.86 (95% CI 0.82 to 0.90)). On the other hand, Monday was among the least popular days to be married, and this was even more pronounced in LEFs (1.5%) than in controls (2.6%) with a relative risk of 0.61 (95% CI 0.50 to 0.74)).

***Figure S1.*** Cohort structure of Danish Longevity-Enriched Families

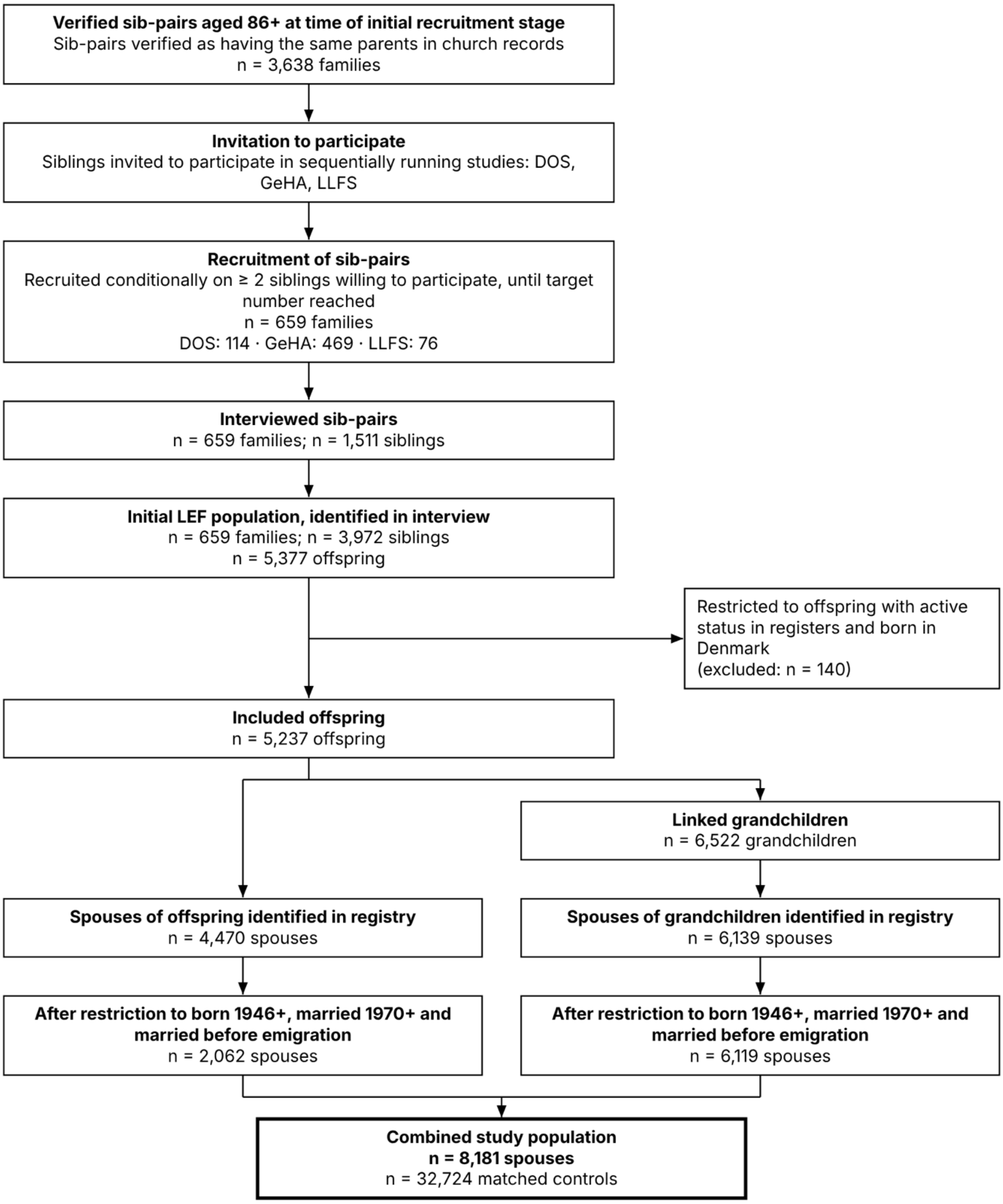

***Table S2.*** Distributions of weekday of marriage in longevity-enriched families and general population matched controls, with relative risk

| Outcome | LEFs | | Controls | | Relative Risk | |
|---|---|---|---|---|---|---|
| | N | % | N | % | RR | 95% CI |
| Weekday | | | | | | |
| Monday | 124 | 1.5% | 832 | 2.5% | 0.60 | (0.49, 0.72) |
| Tuesday | 163 | 2.0% | 879 | 2.7% | 0.74 | (0.63, 0.88) |
| Wednesday | 234 | 2.9% | 1,056 | 3.2% | 0.89 | (0.77, 1.02) |
| Thursday | 365 | 4.5% | 1,607 | 4.9% | 0.91 | (0.81, 1.02) |
| Friday | 788 | 9.6% | 3,508 | 10.7% | 0.90 | (0.83, 0.97) |
| Saturday | 6,343 | 77.5% | 24,138 | 73.8% | 1.05 | (1.04, 1.07) |
| Sunday | 164 | 2.0% | 704 | 2.2% | 0.93 | (0.79, 1.01) |
| Total | 8,181 | 100.0% | 32,724 | 100.0% | | |

**Footnotes**: Overall chi-squared hypothesis test with test statistic = 67.9 and 6 degrees of freedom, $p < 0.0001$. Abbreviations: LEFs (longevity-enriched families), RR (relative risk).

***Figure S3***. Distributions of weekday of marriage in longevity-enriched families and general population matched controls

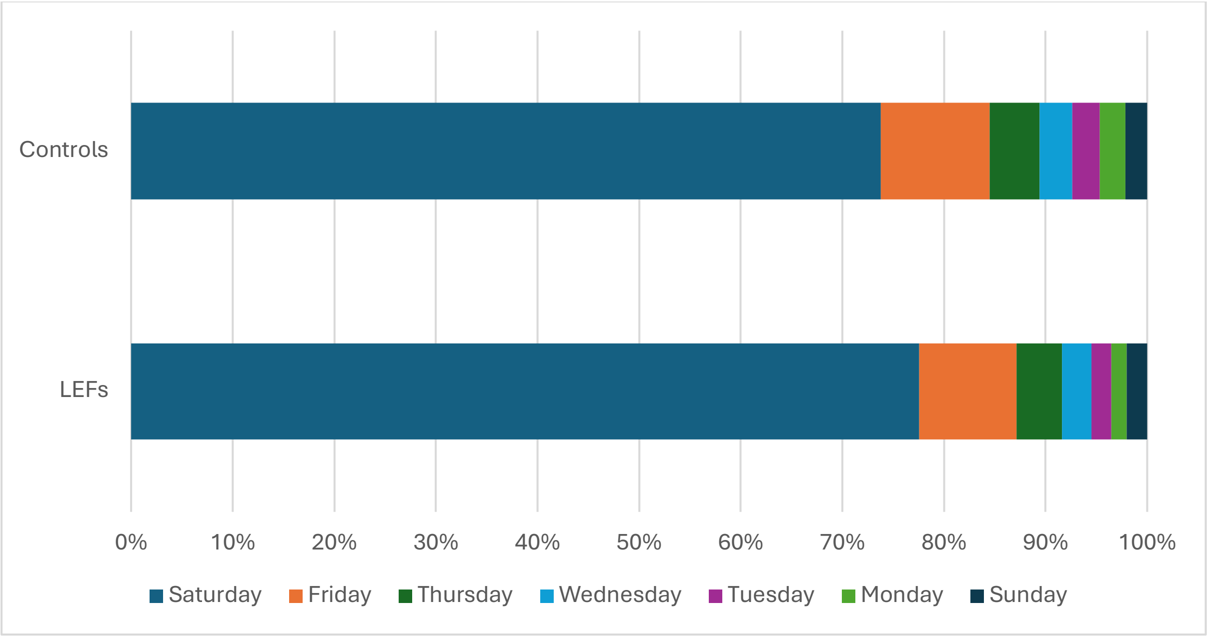



**Footnotes:** none. Abbreviations: LEFs (longevity-enriched families).

#### 2. Additional materials for main analyses

***Figure S4.*** Flow chart for derivation of study population from the general population in Denmark

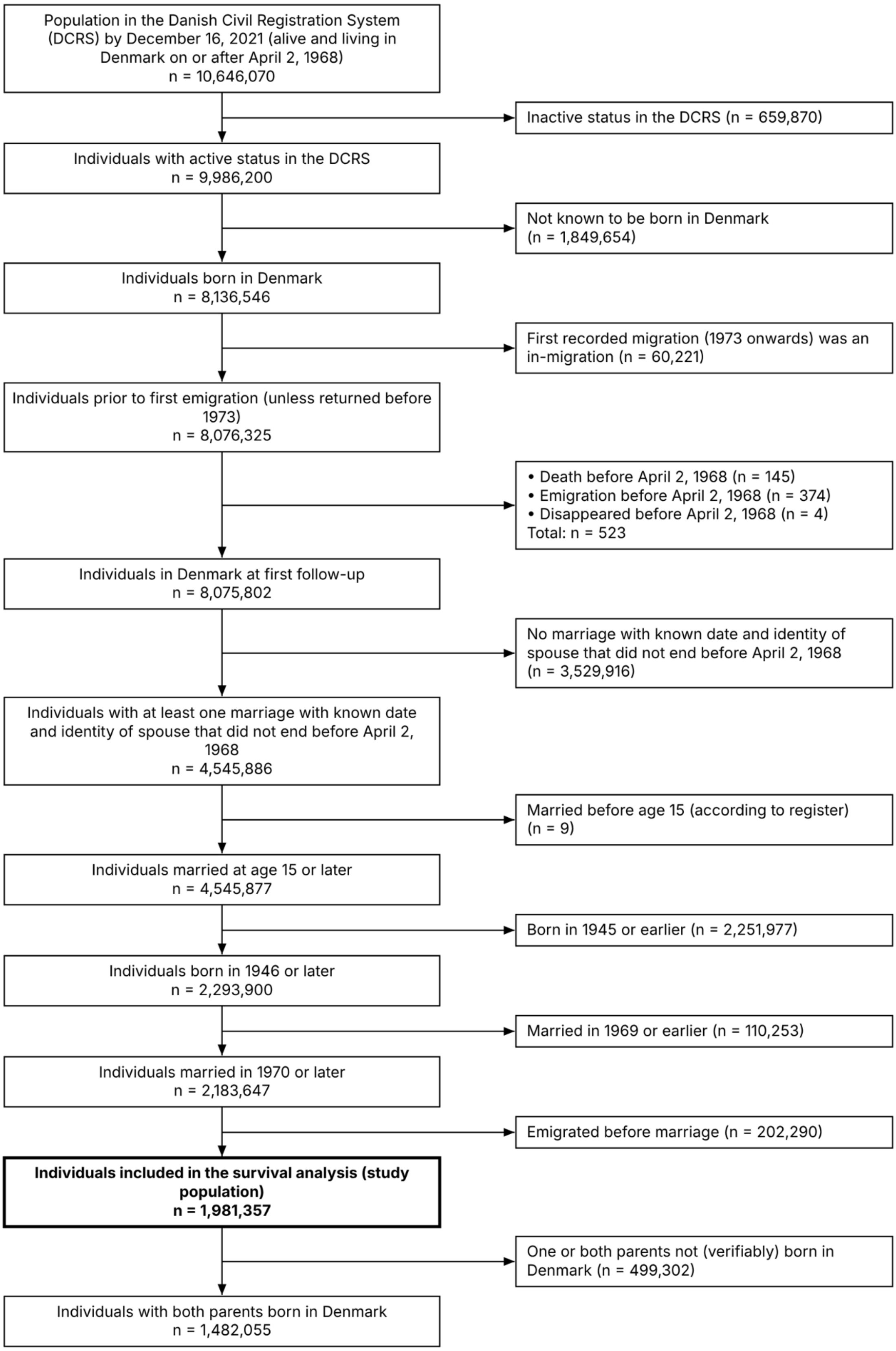

***Table S5.*** Table of follow-up descriptives, stratified by cumulative follow-up periods (Table 2 extension)

| | **Weekday of marriage** | | | | | | | |
|---|---|---|---|---|---|---|---|---|
| | **Any day** | **Monday** | **Tuesday** | **Wednesday** | **Thursday** | **Friday** | **Saturday** | **Sunday** |
| **Number of marriages** | 2,183,647 | 53,133 | 57,544 | 71,899 | 107,377 | 229,500 | 1,618,031 | 46,163 |
| Individuals excluded before follow-up | 202,290 | 6,864 | 6,804 | 8,557 | 12,143 | 24,999 | 138,578 | 4,345 |
| **Marriages during follow-up (n)** | 1,981,357 | 46,269 | 50,740 | 63,342 | 95,234 | 204,501 | 1,479,453 | 41,818 |
| Age at start of follow-up, median | 28.1 | 29.7 | 29.8 | 29.8 | 29.5 | 29.5 | 27.7 | 27.5 |
| Q1–Q3 | (24.4, 32.3) | (25.3, 35.2) | (25.5, 35.5) | (25.4, 35.3) | (25.3, 34.8) | (25.1, 34.7) | (24.2, 31.6) | (24.0, 31.9) |
| Age at end of follow-up, median | 55.4 | 52.4 | 54.2 | 53.7 | 54.3 | 55.3 | 55.6 | 55.5 |
| Q1–Q3 | (44.6, 64.7) | (41.2, 63.1) | (42.8, 63.9) | (42.5, 64.1) | (42.7, 64.3) | (43.8, 64.9) | (45.1, 64.7) | (43.2, 65.6) |
| Median follow-up time (years) | 24.3 | 18.4 | 19.4 | 19.3 | 20.3 | 21.4 | 25.4 | 24.6 |
| Q1–Q3 | (12.7, 36.6) | (8.2, 31.0) | (9.8, 31.8) | (9.0, 32.4) | (9.8, 33.4) | (10.9, 34.7) | (13.7, 37.5) | (11.3, 38.7) |
| **Follow-up until day of marriage** | | | | | | | | |
| No. of individuals | 1,981,357 | | | | | | | |
| Person-years | 5,425 | | | | | | | |
| No. of deaths | 47 | | | | | | | |
| Crude mortality rate (per 10,000 PY) | 86.6 | | | | | | | |
| **Follow-up until 7 days after marriage** | | | | | | | | |
| No. of individuals | 1,981,357 | | | | | | | |
| Person-years | 43,376 | | | | | | | |
| No. of deaths | 403 | | | | | | | |
| Crude mortality rate (per 10,000 PY) | 92.9 | | | | | | | |
| **Follow-up until 1 year after marriage** | | | | | | | | |
| No. of individuals | 1,981,357 | 46,269 | 50,740 | 63,342 | 95,234 | 204,501 | 1,479,453 | 41,818 |
| Person-years | 1,953,704 | 45,100 | 49,502 | 61,954 | 93,004 | 200,534 | 1,462,540 | 41,070 |
| No. of deaths | 2,974 | 232 | 285 | 287 | 379 | 542 | 1,099 | 150 |
| Crude mortality rate (per 10,000 PY) | 15.2 | 51.4 | 57.6 | 46.3 | 40.8 | 27.0 | 7.5 | 36.5 |
| **Follow-up until 2 years after marriage** | | | | | | | | |
| No. of individuals | 1,981,357 | 46,269 | 50,740 | 63,342 | 95,234 | 204,501 | 1,479,453 | 41,818 |
| Person-years | 3,858,665 | 88,547 | 97,175 | 121,820 | 182,664 | 394,740 | 2,892,768 | 80,950 |
| No. of deaths | 4,401 | 302 | 354 | 383 | 511 | 769 | 1,898 | 184 |
| Crude mortality rate (per 10,000 PY) | 11.4 | 34.1 | 36.4 | 31.4 | 28.0 | 19.5 | 6.6 | 22.7 |
| **Follow-up until 3 years after marriage** | | | | | | | | |
| No. of individuals | 1,981,357 | 46,269 | 50,740 | 63,342 | 95,234 | 204,501 | 1,479,453 | 41,818 |
| Person-years | 5,723,300 | 130,532 | 143,504 | 180,111 | 269,179 | 583,990 | 4,296,292 | 119,692 |
| No. of deaths | 5,773 | 360 | 411 | 441 | 627 | 969 | 2,764 | 201 |
| Crude mortality rate (per 10,000 PY) | 10.1 | 27.6 | 28.6 | 24.5 | 23.3 | 16.6 | 6.4 | 16.8 |
| **Follow-up until 5 years after marriage** | | | | | | | | |
| No. of individuals | 1,981,357 | 46,269 | 50,740 | 63,342 | 95,234 | 204,501 | 1,479,453 | 41,818 |
| Person-years | 9,330,910 | 210,568 | 232,301 | 291,833 | 434,703 | 947,996 | 7,019,198 | 194,312 |
| No. of deaths | 8,463 | 470 | 526 | 566 | 836 | 1,392 | 4,409 | 264 |
| Crude mortality rate (per 10,000 PY) | 9.1 | 22.3 | 22.6 | 19.4 | 19.2 | 14.7 | 6.3 | 13.6 |

| | | | | | | | | |
|---|---|---|---|---|---|---|---|---|
| **Follow-up until end of 2021 / 50 years after marriage** | | | | | | | | |
| No. of individuals | 1,981,357 | 46,269 | 50,740 | 63,342 | 95,234 | 204,501 | 1,479,453 | 41,818 |
| Person-years | 49,102,294 | 954,053 | 1,081,227 | 1,359,027 | 2,089,971 | 4,691,935 | 37,872,593 | 1,053,489 |
| No. of deaths | 135,834 | 3,797 | 4,171 | 5,046 | 7,095 | 15,959 | 96,325 | 3,441 |
| Crude mortality rate (per 10,000 PY) | 27.7 | 39.8 | 38.6 | 37.1 | 33.9 | 34.0 | 25.4 | 32.7 |

***Table S6.*** Cumulative mortality for each day of the week at ten year intervals (corresponding to Figure 3)

| | **Cumulative mortality at different times after marriage** | | | | |
|---|---|---|---|---|---|
| **Weekday of marriage** | **10 years** | **20 years** | **30 years** | **40 years** | **50 years** |
| Saturday | 0.7% | 2.1% | 5.1% | 11.0% | 21.5% |
| 95% CI | (0.7%–0.7%) | (2.1%–2.1%) | (5.1%–5.2%) | (10.9%–11.1%) | (21.3%–21.6%) |
| Monday | 1.9% | 4.5% | 9.4% | 17.8% | 30.8% |
| 95% CI | (1.8%–2.1%) | (4.2%–4.7%) | (9.0%–9.8%) | (17.1%–18.4%) | (29.6%–32.0%) |
| Tuesday | 2.0% | 4.5% | 8.9% | 16.9% | 31.2% |
| 95% CI | (1.8%–2.1%) | (4.2%–4.7%) | (8.6%–9.3%) | (16.3%–17.5%) | (30.0%–32.4%) |
| Wednesday | 1.6% | 4.0% | 8.7% | 16.3% | 29.1% |
| 95% CI | (1.5%–1.7%) | (3.8%–4.2%) | (8.3%–9.0%) | (15.8%–16.8%) | (28.1%–30.1%) |
| Thursday | 1.6% | 3.8% | 7.6% | 14.9% | 27.0% |
| 95% CI | (1.5%–1.7%) | (3.7%–3.9%) | (7.4%–7.9%) | (14.5%–15.3%) | (26.2%–27.8%) |
| Friday | 1.4% | 3.6% | 7.8% | 14.9% | 27.0% |
| 95% CI | (1.3%–1.4%) | (3.5%–3.7%) | (7.6%–8.0%) | (14.6%–15.1%) | (26.4%–27.5%) |
| Sunday | 1.1% | 2.8% | 6.3% | 13.1% | 24.4% |
| 95% CI | (1.0%–1.2%) | (2.6%–3.0%) | (6.0%–6.7%) | (12.6%–13.6%) | (23.5%–25.4%) |

***Table S7.*** Absolute differences in cumulative mortality for each day of week relative to Saturday at 10 year intervals (corresponding to Figure 3)

| | **Time after marriage** | | | | |
|---|---|---|---|---|---|
| **Weekday of marriage** | **10 years** | **20 years** | **30 years** | **40 years** | **50 years** |
| **Cumulative mortality** | | | | | |
| Saturday (ref.) | 0.7% | 2.1% | 5.1% | 11.0% | 21.5% |
| 95% CI | (0.7%–0.7%) | (2.1%–2.1%) | (5.1%–5.2%) | (10.9%–11.1%) | (21.3%–21.6%) |
| **Difference in cumulative mortality vs Saturday** | | | | | |
| Monday | 1.2% | 2.3% | 4.2% | 6.8% | 9.3% |
| 95% CI | (1.1%–1.4%) | (2.1%–2.6%) | (3.8%–4.6%) | (6.1%–7.4%) | (8.1%–10.5%) |
| Tuesday | 1.3% | 2.3% | 3.8% | 5.9% | 9.7% |
| 95% CI | (1.1%–1.4%) | (2.1%–2.5%) | (3.4%–4.1%) | (5.3%–6.5%) | (8.5%–10.9%) |
| Wednesday | 0.9% | 1.9% | 3.5% | 5.3% | 7.6% |
| 95% CI | (0.8%–1.0%) | (1.7%–2.1%) | (3.2%–3.8%) | (4.8%–5.8%) | (6.6%–8.6%) |
| Thursday | 0.9% | 1.7% | 2.5% | 3.9% | 5.6% |
| 95% CI | (0.8%–1.0%) | (1.5%–1.8%) | (2.3%–2.7%) | (3.5%–4.3%) | (4.7%–6.4%) |
| Friday | 0.7% | 1.5% | 2.7% | 3.8% | 5.5% |
| 95% CI | (0.6%–0.7%) | (1.4%–1.6%) | (2.5%–2.8%) | (3.6%–4.1%) | (5.0%–6.1%) |
| Sunday | 0.4% | 0.7% | 1.2% | 2.1% | 3.0% |
| 95% CI | (0.3%–0.5%) | (0.5%–0.9%) | (0.9%–1.5%) | (1.6%–2.6%) | (2.0%–3.9%) |

***Table S8.*** Table of hazard ratios from Cox proportional hazard regression models with and without adjustment for socioeconomic factors (corresponding to Figure 4)

| | Unadjusted analysis (other than through stratification on year of marriage) | | Adjusted for highest attained education at age 30 | | Adjusted for highest attained education and income at age 30 | | Adjusted for highest attained education and income at marriage | | Adjusted for highest attained education at age 30 and income at marriage | |
| --- | --- | --- | --- | --- | --- | --- | --- | --- | --- | --- |
| | **HR** | **95% CI** | **HR** | **95% CI** | **HR** | **95% CI** | **HR** | **95% CI** | **HR** | **95% CI** |
| **Weekday of marriage (ref. Saturday)** | | | | | | | | | | |
| Monday | 1.48 | 1.44–1.53 | 1.45 | 1.40–1.50 | 1.42 | 1.37–1.46 | 1.42 | 1.37–1.47 | 1.42 | 1.37–1.46 |
| Tuesday | 1.42 | 1.37–1.46 | 1.38 | 1.34–1.43 | 1.36 | 1.32–1.40 | 1.34 | 1.30–1.39 | 1.34 | 1.30–1.39 |
| Wednesday | 1.35 | 1.31–1.38 | 1.32 | 1.28–1.36 | 1.30 | 1.26–1.34 | 1.31 | 1.27–1.35 | 1.31 | 1.27–1.35 |
| Thursday | 1.25 | 1.22–1.28 | 1.23 | 1.20–1.26 | 1.21 | 1.18–1.24 | 1.22 | 1.19–1.25 | 1.22 | 1.19–1.25 |
| Friday | 1.24 | 1.22–1.26 | 1.22 | 1.20–1.24 | 1.20 | 1.18–1.22 | 1.20 | 1.18–1.22 | 1.20 | 1.18–1.22 |
| Sunday | 1.18 | 1.14–1.22 | 1.15 | 1.11–1.19 | 1.13 | 1.09–1.17 | 1.13 | 1.10–1.17 | 1.13 | 1.10–1.17 |

***Table S9.*** Table of hazard ratios from Cox proportional hazard regression models by period of follow-up (corresponding to Figure 5)

| | Monday | | Tuesday | | Wednesday | | Thursday | | Friday | | Sunday | |
| --- | --- | --- | --- | --- | --- | --- | --- | --- | --- | --- | --- | --- |
| | **HR** | **95% CI** | **HR** | **95% CI** | **HR** | **95% CI** | **HR** | **95% CI** | **HR** | **95% CI** | **HR** | **95% CI** |
| **Time interval of follow-up** | | | | | | | | | | | | |
| Entire follow-up period | 1.48 | 1.44–1.53 | 1.42 | 1.37–1.46 | 1.35 | 1.31–1.38 | 1.25 | 1.22–1.28 | 1.24 | 1.22–1.26 | 1.18 | 1.14–1.22 |
| 1st–2nd year of marriage | 2.91 | 2.57–3.29 | 2.88 | 2.56–3.24 | 2.64 | 2.35–2.95 | 2.39 | 2.16–2.64 | 1.81 | 1.66–1.98 | 3.26 | 2.80–3.80 |
| 3rd–5th year of marriage | 1.67 | 1.42–1.96 | 1.45 | 1.24–1.69 | 1.24 | 1.07–1.45 | 1.53 | 1.36–1.72 | 1.38 | 1.27–1.51 | 1.15 | 0.92–1.44 |
| 6th–10th year of marriage | 1.68 | 1.49–1.89 | 1.66 | 1.49–1.85 | 1.35 | 1.21–1.50 | 1.28 | 1.16–1.41 | 1.36 | 1.28–1.46 | 1.12 | 0.95–1.31 |
| 11th–20th year of marriage | 1.44 | 1.33–1.55 | 1.36 | 1.27–1.46 | 1.32 | 1.24–1.42 | 1.27 | 1.20–1.34 | 1.27 | 1.22–1.32 | 1.16 | 1.06–1.27 |
| 21st–30th year of marriage | 1.43 | 1.34–1.54 | 1.30 | 1.22–1.39 | 1.36 | 1.28–1.44 | 1.14 | 1.08–1.20 | 1.23 | 1.19–1.28 | 1.15 | 1.07–1.23 |
| 31st–40th year of marriage | 1.39 | 1.30–1.49 | 1.33 | 1.24–1.42 | 1.27 | 1.20–1.35 | 1.19 | 1.13–1.25 | 1.17 | 1.13–1.21 | 1.15 | 1.08–1.23 |
| 41st–50th year of marriage | 1.37 | 1.27–1.49 | 1.40 | 1.30–1.51 | 1.28 | 1.20–1.37 | 1.21 | 1.14–1.28 | 1.19 | 1.14–1.24 | 1.11 | 1.03–1.19 |
| **Follow-up from marriage until** | | | | | | | | | | | | |
| Entire follow-up period | 1.49 | 1.44–1.54 | 1.42 | 1.38–1.46 | 1.35 | 1.31–1.38 | 1.25 | 1.22–1.28 | 1.24 | 1.22–1.26 | 1.18 | 1.14–1.22 |
| 2 years after marriage | 2.91 | 2.57–3.29 | 2.88 | 2.56–3.24 | 2.63 | 2.35–2.95 | 2.39 | 2.16–2.65 | 1.81 | 1.66–1.98 | 3.26 | 2.80–3.80 |
| 5 years after marriage | 2.25 | 2.04–2.48 | 2.13 | 1.94–2.34 | 1.90 | 1.73–2.08 | 1.92 | 1.78–2.07 | 1.57 | 1.48–1.67 | 2.08 | 1.84–2.36 |
| 10 years after marriage | 1.97 | 1.83–2.12 | 1.89 | 1.76–2.03 | 1.63 | 1.52–1.74 | 1.61 | 1.52–1.70 | 1.46 | 1.40–1.53 | 1.58 | 1.43–1.74 |
| 20 years after marriage | 1.66 | 1.58–1.75 | 1.59 | 1.51–1.67 | 1.45 | 1.38–1.52 | 1.41 | 1.35–1.46 | 1.35 | 1.31–1.39 | 1.32 | 1.23–1.41 |
| 30 years after marriage | 1.57 | 1.50–1.63 | 1.47 | 1.41–1.53 | 1.40 | 1.35–1.46 | 1.29 | 1.25–1.33 | 1.29 | 1.26–1.32 | 1.23 | 1.18–1.30 |
| 40 years after marriage | 1.51 | 1.46–1.57 | 1.42 | 1.38–1.47 | 1.36 | 1.32–1.41 | 1.26 | 1.22–1.29 | 1.25 | 1.23–1.27 | 1.20 | 1.16–1.25 |
| 50 years after marriage | 1.49 | 1.44–1.54 | 1.42 | 1.38–1.46 | 1.35 | 1.31–1.38 | 1.25 | 1.22–1.28 | 1.24 | 1.22–1.26 | 1.18 | 1.14–1.22 |
| **Time of entry (follow-up from)** | | | | | | | | | | | | |
| Marriage (entire follow-up) | 1.48 | 1.44–1.53 | 1.42 | 1.37–1.46 | 1.35 | 1.31–1.38 | 1.25 | 1.22–1.28 | 1.24 | 1.22–1.26 | 1.18 | 1.14–1.22 |
| 2 years after marriage | 1.44 | 1.39–1.49 | 1.37 | 1.32–1.41 | 1.31 | 1.27–1.34 | 1.21 | 1.18–1.24 | 1.23 | 1.20–1.25 | 1.14 | 1.10–1.18 |
| 5 years after marriage | 1.43 | 1.38–1.48 | 1.36 | 1.32–1.41 | 1.31 | 1.27–1.35 | 1.20 | 1.17–1.23 | 1.22 | 1.20–1.24 | 1.14 | 1.10–1.18 |
| 10 years after marriage | 1.41 | 1.36–1.47 | 1.34 | 1.29–1.39 | 1.31 | 1.27–1.35 | 1.20 | 1.16–1.23 | 1.21 | 1.19–1.23 | 1.14 | 1.10–1.18 |
| 20 years after marriage | 1.41 | 1.35–1.47 | 1.34 | 1.28–1.39 | 1.30 | 1.26–1.35 | 1.18 | 1.14–1.21 | 1.20 | 1.17–1.22 | 1.13 | 1.09–1.18 |
| 30 years after marriage | 1.39 | 1.32–1.47 | 1.36 | 1.29–1.43 | 1.28 | 1.22–1.34 | 1.20 | 1.15–1.24 | 1.18 | 1.15–1.21 | 1.13 | 1.08–1.18 |
| 40 years after marriage | 1.40 | 1.29–1.51 | 1.40 | 1.30–1.51 | 1.28 | 1.20–1.37 | 1.20 | 1.14–1.27 | 1.19 | 1.14–1.24 | 1.10 | 1.03–1.18 |

### 3. Subgroup analyses

***Table S10.*** Table of baseline descriptives for men, stratified by weekday of marriage

| | **Weekday of marriage** | | | | | | | |
|---|---|---|---|---|---|---|---|---|
| | **Any day** | **Monday** | **Tuesday** | **Wednesday** | **Thursday** | **Friday** | **Saturday** | **Sunday** |
| **Marriages included for follow-up** | 982,873 | 22,816 | 25,101 | 31,330 | 47,409 | 102,446 | 733,573 | 20,198 |
| **Males** | | | | | | | | |
| n | 982,873 | 22,816 | 25,101 | 31,330 | 47,409 | 102,446 | 733,573 | 20,198 |
| % | 100.0% | 100.0% | 100.0% | 100.0% | 100.0% | 100.0% | 100.0% | 100.0% |
| **Birth year** | | | | | | | | |
| Median | 1964 | 1966 | 1965 | 1965 | 1964 | 1963 | 1963 | 1963 |
| Q1–Q3 | (1954, 1974) | (1955, 1976) | (1955, 1975) | (1955, 1976) | (1955, 1975) | (1954, 1974) | (1954, 1973) | (1953, 1975) |
| **Age at marriage** | | | | | | | | |
| Median | 29.3 | 31.0 | 31.2 | 31.0 | 30.6 | 30.4 | 28.8 | 28.8 |
| Q1–Q3 | (25.6, 33.6) | (26.8, 36.9) | (27.0, 37.2) | (26.8, 36.9) | (26.7, 36.2) | (26.5, 36.0) | (25.4, 32.8) | (25.1, 33.4) |
| **Year of marriage** | | | | | | | | |
| Median | 1996 | 2001 | 2000 | 2001 | 2000 | 1998 | 1994 | 1995 |
| Q1–Q3 | (1983, 2007) | (1989, 2011) | (1988, 2010) | (1987, 2011) | (1987, 2010) | (1985, 2009) | (1982, 2006) | (1981, 2008) |
| **Marriage in high season (May–Sep)** | | | | | | | | |
| n | 604,006 | 10,944 | 12,196 | 14,357 | 21,761 | 52,788 | 481,439 | 10,521 |
| % | 61.5% | 48.0% | 48.6% | 45.8% | 45.9% | 51.5% | 65.6% | 52.1% |
| **Education at age 30** | | | | | | | | |
| Median | 3 | 3 | 3 | 3 | 3 | 3 | 3 | 3 |
| Q1–Q3 | (3, 5) | (3, 5) | (3, 5) | (3, 5) | (3, 5) | (3, 5) | (3, 5) | (3, 3) |
| **Education at marriage** | | | | | | | | |
| Median | 3 | 3 | 3 | 3 | 3 | 3 | 3 | 3 |
| Q1–Q3 | (3, 3) | (2, 5) | (3, 5) | (3, 5) | (3, 5) | (2, 5) | (3, 3) | (2, 3) |
| **Income at age 30 (in 1000s)** | | | | | | | | |
| Median | 119 | 120 | 117 | 118 | 118 | 114 | 120 | 115 |
| Q1–Q3 | (81, 175) | (79, 182) | (78, 176) | (78, 181) | (78, 178) | (77, 172) | (82, 175) | (77, 172) |
| **Income at year of marriage (in 1000s)** | | | | | | | | |
| Median | 127 | 149 | 146 | 147 | 143 | 136 | 123 | 119 |
| Q1–Q3 | (76, 202) | (85, 230) | (83, 224) | (82, 228) | (81, 224) | (78, 217) | (75, 195) | (71, 199) |

***Table S11.*** Table of baseline descriptives for women, stratified by weekday of marriage

| | Weekday of marriage | | | | | | | |
|---|---|---|---|---|---|---|---|---|
| | **Any day** | **Monday** | **Tuesday** | **Wednesday** | **Thursday** | **Friday** | **Saturday** | **Sunday** |
| **Marriages included for follow-up** | 998,484 | 23,453 | 25,639 | 32,012 | 47,825 | 102,055 | 745,880 | 21,620 |
| **Males** | | | | | | | | |
| n | 0 | 0 | 0 | 0 | 0 | 0 | 0 | 0 |
| % | 0.0% | 0.0% | 0.0% | 0.0% | 0.0% | 0.0% | 0.0% | 0.0% |
| **Birth year** | | | | | | | | |
| Median | 1965 | 1966 | 1965 | 1966 | 1965 | 1964 | 1965 | 1963 |
| Q1–Q3 | (1956, 1975) | (1955, 1978) | (1955, 1977) | (1955, 1977) | (1956, 1977) | (1955, 1976) | (1956, 1975) | (1953, 1975) |
| **Age at marriage** | | | | | | | | |
| Median | 26.9 | 28.2 | 28.4 | 28.4 | 28.1 | 28.1 | 26.5 | 26.3 |
| Q1–Q3 | (23.4, 30.8) | (24.2, 33.3) | (24.4, 33.7) | (24.3, 33.6) | (24.1, 33.1) | (24.0, 33.1) | (23.2, 30.2) | (23.0, 30.4) |
| **Year of marriage** | | | | | | | | |
| Median | 1994 | 1999 | 1998 | 1998 | 1998 | 1996 | 1993 | 1992 |
| Q1–Q3 | (1981, 2006) | (1985, 2010) | (1985, 2009) | (1984, 2010) | (1984, 2009) | (1982, 2008) | (1981, 2005) | (1977, 2007) |
| **Marriage in high season (May–Sep)** | | | | | | | | |
| n | 611,013 | 11,158 | 12,205 | 14,538 | 21,711 | 52,409 | 487,828 | 11,164 |
| % | 61.2% | 47.6% | 47.6% | 45.4% | 45.4% | 51.4% | 65.4% | 51.6% |
| **Education at age 30** | | | | | | | | |
| Median | 3 | 3 | 3 | 3 | 3 | 3 | 3 | 3 |
| Q1–Q3 | (3, 6) | (2, 6) | (2, 6) | (2, 6) | (2, 6) | (2, 6) | (3, 6) | (2, 5) |
| **Education at marriage** | | | | | | | | |
| Median | 3 | 3 | 3 | 3 | 3 | 3 | 3 | 3 |
| Q1–Q3 | (2, 5) | (2, 6) | (2, 6) | (2, 6) | (2, 6) | (2, 6) | (2, 5) | (2, 3) |
| **Income at age 30 (in 1000s)** | | | | | | | | |
| Median | 111 | 111 | 109 | 109 | 110 | 107 | 112 | 105 |
| Q1–Q3 | (74, 160) | (70, 165) | (70, 158) | (71, 163) | (72, 162) | (72, 156) | (75, 160) | (65, 155) |
| **Income at year of marriage (in 1000s)** | | | | | | | | |
| Median | 98 | 110 | 109 | 111 | 109 | 105 | 96 | 90 |
| Q1–Q3 | (59, 160) | (59, 181) | (60, 175) | (60, 182) | (61, 177) | (59, 171) | (58, 155) | (54, 154) |

***Table S12.*** Table of follow-up descriptives for men, stratified by weekday of marriage

| | Weekday of marriage | | | | | | | |
|---|---|---|---|---|---|---|---|---|
| | **Any day** | **Monday** | **Tuesday** | **Wednesday** | **Thursday** | **Friday** | **Saturday** | **Sunday** |
| **Number of marriages** | 1,078,758 | 26,273 | 28,475 | 35,592 | 53,416 | 114,787 | 797,880 | 22,335 |
| Individuals excluded before follow-up | 95,885 | 3,457 | 3,374 | 4,262 | 6,007 | 12,341 | 64,307 | 2,137 |
| **Marriages during follow-up (n)** | 982,873 | 22,816 | 25,101 | 31,330 | 47,409 | 102,446 | 733,573 | 20,198 |
| Age at start of follow-up, median | 29.2 | 31.0 | 31.2 | 31.0 | 30.6 | 30.4 | 28.8 | 28.8 |
| Q1–Q3 | (25.6, 33.6) | (26.8, 36.9) | (27.0, 37.2) | (26.8, 36.9) | (26.7, 36.2) | (26.5, 36.0) | (25.4, 32.8) | (25.1, 33.4) |
| Age at end of follow-up, median | 55.6 | 52.6 | 54.2 | 53.9 | 54.5 | 55.4 | 55.9 | 55.4 |
| Q1–Q3 | (45.1, 65.0) | (41.8, 62.9) | (43.3, 64.0) | (43.1, 64.1) | (43.4, 64.5) | (44.5, 65.2) | (45.7, 65.1) | (43.6, 65.5) |
| Median follow-up time (years) | 23.3 | 17.4 | 18.2 | 18.0 | 19.1 | 20.3 | 24.5 | 23.0 |
| Q1–Q3 | (12.3, 35.4) | (7.7, 28.6) | (9.2, 29.5) | (9.0, 30.3) | (9.2, 31.6) | (10.4, 33.3) | (13.4, 36.4) | (11.2, 36.6) |
| **Follow-up until day of marriage** | | | | | | | | |
| No. of individuals | 982,873 | | | | | | | |
| Person-years | 2,691 | | | | | | | |
| No. of deaths | 27 | | | | | | | |
| Crude mortality rate (per 10,000 PY) | 100.3 | | | | | | | |
| **Follow-up until 7 days after marriage** | | | | | | | | |
| No. of individuals | 982,873 | | | | | | | |
| Person-years | 21,519 | | | | | | | |
| No. of deaths | 224 | | | | | | | |
| Crude mortality rate (per 10,000 PY) | 104.1 | | | | | | | |
| **Follow-up until 1 year after marriage** | | | | | | | | |
| No. of individuals | 982,873 | 22,816 | 25,101 | 31,330 | 47,409 | 102,446 | 733,573 | 20,198 |
| Person-years | 969,357 | 22,250 | 24,485 | 30,634 | 46,265 | 100,481 | 725,402 | 19,839 |
| No. of deaths | 1,831 | 131 | 167 | 177 | 244 | 320 | 702 | 90 |
| Crude mortality rate (per 10,000 PY) | 18.9 | 58.9 | 68.2 | 57.8 | 52.7 | 31.8 | 9.7 | 45.4 |
| **Follow-up until 2 years after marriage** | | | | | | | | |
| No. of individuals | 982,873 | 22,816 | 25,101 | 31,330 | 47,409 | 102,446 | 733,573 | 20,198 |
| Person-years | 1,914,106 | 43,680 | 48,029 | 60,219 | 90,822 | 197,716 | 1,434,556 | 39,085 |
| No. of deaths | 2,762 | 176 | 216 | 237 | 332 | 463 | 1,227 | 111 |
| Crude mortality rate (per 10,000 PY) | 14.4 | 40.3 | 45.0 | 39.4 | 36.6 | 23.4 | 8.6 | 28.4 |
| **Follow-up until 3 years after marriage** | | | | | | | | |
| No. of individuals | 982,873 | 22,816 | 25,101 | 31,330 | 47,409 | 102,446 | 733,573 | 20,198 |
| Person-years | 2,838,220 | 64,364 | 70,872 | 88,985 | 133,758 | 292,407 | 2,130,069 | 57,766 |
| No. of deaths | 3,651 | 216 | 254 | 275 | 412 | 598 | 1,774 | 122 |
| Crude mortality rate (per 10,000 PY) | 12.9 | 33.6 | 35.8 | 30.9 | 30.8 | 20.5 | 8.3 | 21.1 |
| **Follow-up until 5 years after marriage** | | | | | | | | |
| No. of individuals | 982,873 | 22,816 | 25,101 | 31,330 | 47,409 | 102,446 | 733,573 | 20,198 |
| Person-years | 4,623,912 | 103,686 | 114,566 | 143,969 | 215,733 | 474,270 | 3,478,039 | 93,650 |
| No. of deaths | 5,406 | 286 | 328 | 347 | 547 | 874 | 2,853 | 171 |
| Crude mortality rate (per 10,000 PY) | 11.7 | 27.6 | 28.6 | 24.1 | 25.4 | 18.4 | 8.2 | 18.3 |

| | | | | | | | | |
|---|---|---|---|---|---|---|---|---|
| **Follow-up until end of 2021 / 50 years after marriage** | | | | | | | | |
| No. of individuals | 982,873 | 22,816 | 25,101 | 31,330 | 47,409 | 102,446 | 733,573 | 20,198 |
| Person-years | 23,591,028 | 442,454 | 504,551 | 638,311 | 993,409 | 2,260,047 | 18,266,771 | 485,485 |
| No. of deaths | 80,597 | 2,141 | 2,338 | 2,883 | 4,109 | 9,604 | 57,641 | 1,881 |
| Crude mortality rate (per 10,000 PY) | 34.2 | 48.4 | 46.3 | 45.2 | 41.4 | 42.5 | 31.6 | 38.7 |

***Table S13.*** Table of follow-up descriptives for women, stratified by weekday of marriage

| | **Weekday of marriage** | | | | | | | |
|---|---|---|---|---|---|---|---|---|
| | **Any day** | **Monday** | **Tuesday** | **Wednesday** | **Thursday** | **Friday** | **Saturday** | **Sunday** |
| **Number of marriages** | 1,104,889 | 26,860 | 29,069 | 36,307 | 53,961 | 114,713 | 820,151 | 23,828 |
| Individuals excluded before follow-up | 106,405 | 3,407 | 3,430 | 4,295 | 6,136 | 12,658 | 74,271 | 2,208 |
| **Marriages during follow-up (n)** | 998,484 | 23,453 | 25,639 | 32,012 | 47,825 | 102,055 | 745,880 | 21,620 |
| Age at start of follow-up, median | 26.9 | 28.2 | 28.4 | 28.4 | 28.1 | 28.1 | 26.5 | 26.3 |
| Q1–Q3 | (23.4, 30.8) | (24.1, 33.3) | (24.4, 33.7) | (24.3, 33.6) | (24.1, 33.1) | (24.0, 33.1) | (23.2, 30.2) | (23.0, 30.3) |
| Age at end of follow-up, median | 55.1 | 52.2 | 54.1 | 53.6 | 54.1 | 55.1 | 55.3 | 55.6 |
| Q1–Q3 | (44.0, 64.3) | (40.4, 63.3) | (42.2, 63.8) | (41.8, 64.1) | (42.1, 64.2) | (43.1, 64.6) | (44.6, 64.3) | (42.8, 65.8) |
| Median follow-up time (years) | 25.4 | 19.7 | 21.0 | 20.4 | 21.5 | 22.6 | 26.4 | 26.4 |
| Q1–Q3 | (13.3, 38.0) | (8.8, 33.4) | (10.6, 34.0) | (9.4, 34.5) | (10.4, 34.8) | (11.4, 36.3) | (14.3, 38.6) | (11.9, 40.8) |
| **Follow-up until day of marriage** | | | | | | | | |
| No. of individuals | 998,484 | | | | | | | |
| Person-years | 2,734 | | | | | | | |
| No. of deaths | 20 | | | | | | | |
| Crude mortality rate (per 10,000 PY) | 73.2 | | | | | | | |
| **Follow-up until 7 days after marriage** | | | | | | | | |
| No. of individuals | 998,484 | | | | | | | |
| Person-years | 21,857 | | | | | | | |
| No. of deaths | 179 | | | | | | | |
| Crude mortality rate (per 10,000 PY) | 81.9 | | | | | | | |
| **Follow-up until 1 year after marriage** | | | | | | | | |
| No. of individuals | 998,484 | 23,453 | 25,639 | 32,012 | 47,825 | 102,055 | 745,880 | 21,620 |
| Person-years | 984,347 | 22,850 | 25,017 | 31,320 | 46,739 | 100,053 | 737,138 | 21,231 |
| No. of deaths | 1,143 | 101 | 118 | 110 | 135 | 222 | 397 | 60 |
| Crude mortality rate (per 10,000 PY) | 11.6 | 44.2 | 47.2 | 35.1 | 28.9 | 22.2 | 5.4 | 28.3 |
| **Follow-up until 2 years after marriage** | | | | | | | | |
| No. of individuals | 998,484 | 23,453 | 25,639 | 32,012 | 47,825 | 102,055 | 745,880 | 21,620 |
| Person-years | 1,944,559 | 44,867 | 49,147 | 61,602 | 91,842 | 197,024 | 1,458,212 | 41,865 |
| No. of deaths | 1,639 | 126 | 138 | 146 | 179 | 306 | 671 | 73 |
| Crude mortality rate (per 10,000 PY) | 8.4 | 28.1 | 28.1 | 23.7 | 19.5 | 15.5 | 4.6 | 17.4 |
| **Follow-up until 3 years after marriage** | | | | | | | | |
| No. of individuals | 998,484 | 23,453 | 25,639 | 32,012 | 47,825 | 102,055 | 745,880 | 21,620 |
| Person-years | 2,885,081 | 66,169 | 72,632 | 91,126 | 135,421 | 291,583 | 2,166,223 | 61,927 |
| No. of deaths | 2,122 | 144 | 157 | 166 | 215 | 371 | 990 | 79 |

| | | | | | | | | |
|---|---|---|---|---|---|---|---|---|
| Crude mortality rate (per 10,000 PY) | 7.4 | 21.8 | 21.6 | 18.2 | 15.9 | 12.7 | 4.6 | 12.8 |
| **Follow-up until 5 years after marriage** | | | | | | | | |
| No. of individuals | 998,484 | 23,453 | 25,639 | 32,012 | 47,825 | 102,055 | 745,880 | 21,620 |
| Person-years | 4,706,998 | 106,882 | 117,735 | 147,864 | 218,970 | 473,726 | 3,541,159 | 100,661 |
| No. of deaths | 3,057 | 184 | 198 | 219 | 289 | 518 | 1,556 | 93 |
| Crude mortality rate (per 10,000 PY) | 6.5 | 17.2 | 16.8 | 14.8 | 13.2 | 10.9 | 4.4 | 9.2 |
| **Follow-up until end of 2021 / 50 years after marriage** | | | | | | | | |
| No. of individuals | 998,484 | 23,453 | 25,639 | 32,012 | 47,825 | 102,055 | 745,880 | 21,620 |
| Person-years | 25,511,265 | 511,598 | 576,676 | 720,716 | 1,096,562 | 2,431,888 | 19,605,822 | 568,004 |
| No. of deaths | 55,237 | 1,656 | 1,833 | 2,163 | 2,986 | 6,355 | 38,684 | 1,560 |
| Crude mortality rate (per 10,000 PY) | 21.7 | 32.4 | 31.8 | 30.0 | 27.2 | 26.1 | 19.7 | 27.5 |

***Figure S14.*** Kaplan Meier cumulative mortality for men, stratified by weekday of marriage

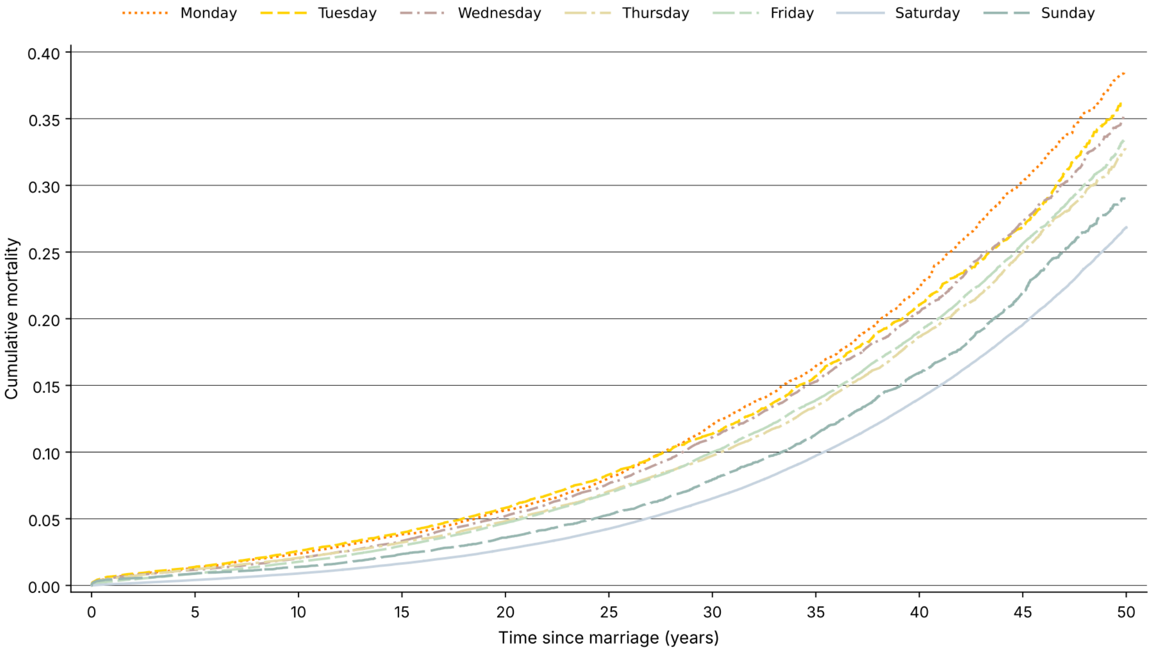


***Figure S15.*** Kaplan Meier cumulative mortality for women, stratified by weekday of marriage

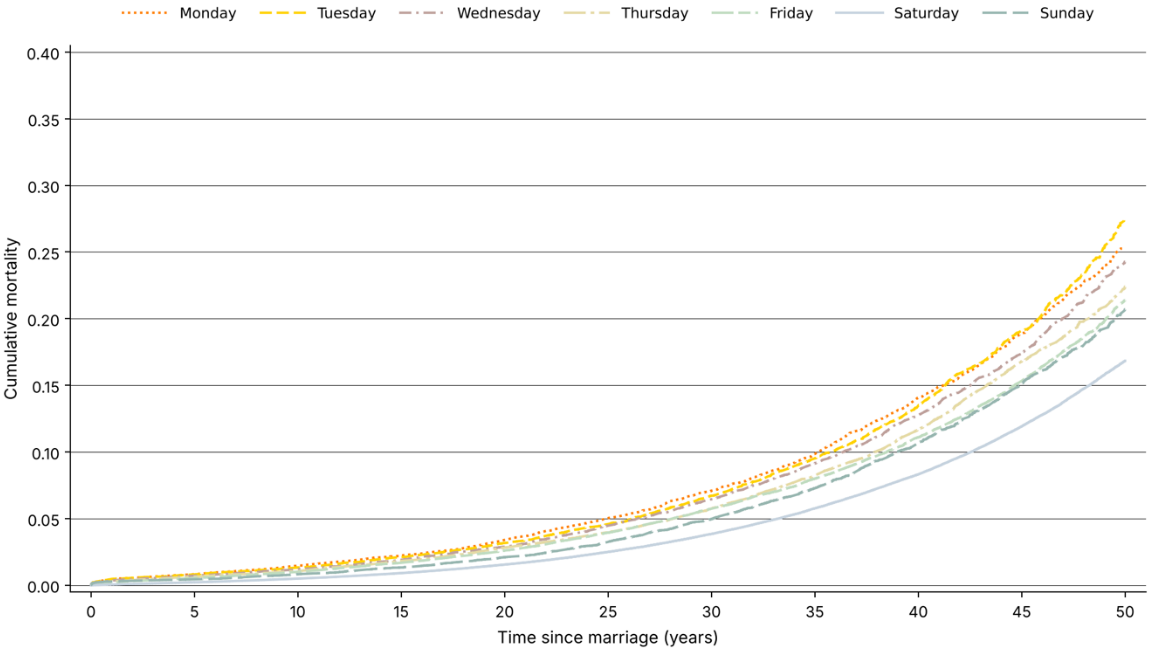

***Table S16.*** Table of hazard ratios from Cox proportional hazard regression models with and without adjustment for socioeconomic factors for men

| | Unadjusted analysis (other than through stratification on year of marriage) | | Adjusted for highest attained education at age 30 | | Adjusted for highest attained education and income at age 30 | | Adjusted for highest attained education and income at marriage | | Adjusted for highest attained education at age 30 and income at marriage | |
|---|---|---|---|---|---|---|---|---|---|---|
| | **HR** | **95% CI** | **HR** | **95% CI** | **HR** | **95% CI** | **HR** | **95% CI** | **HR** | **95% CI** |
| **Weekday of marriage (ref. Saturday)** | | | | | | | | | | |
| Monday | 1.49 | 1.43–1.56 | 1.48 | 1.41–1.54 | 1.44 | 1.38–1.50 | 1.42 | 1.36–1.49 | 1.42 | 1.36–1.48 |
| Tuesday | 1.40 | 1.34–1.46 | 1.39 | 1.33–1.45 | 1.36 | 1.30–1.42 | 1.32 | 1.26–1.37 | 1.32 | 1.27–1.38 |
| Wednesday | 1.34 | 1.29–1.40 | 1.33 | 1.28–1.38 | 1.30 | 1.25–1.35 | 1.31 | 1.26–1.36 | 1.31 | 1.26–1.36 |
| Thursday | 1.24 | 1.20–1.28 | 1.23 | 1.19–1.27 | 1.20 | 1.16–1.24 | 1.21 | 1.18–1.25 | 1.21 | 1.18–1.25 |
| Friday | 1.26 | 1.23–1.28 | 1.24 | 1.21–1.26 | 1.21 | 1.19–1.24 | 1.22 | 1.19–1.25 | 1.22 | 1.20–1.25 |
| Sunday | 1.15 | 1.10–1.20 | 1.12 | 1.07–1.18 | 1.10 | 1.05–1.15 | 1.09 | 1.04–1.14 | 1.09 | 1.04–1.14 |

***Table S17.*** Table of hazard ratios from Cox proportional hazard regression models with and without adjustment for socioeconomic factors for women

| | Unadjusted analysis (other than through stratification on year of marriage) | | Adjusted for highest attained education at age 30 | | Adjusted for highest attained education and income at age 30 | | Adjusted for highest attained education and income at marriage | | Adjusted for highest attained education at age 30 and income at marriage | |
|---|---|---|---|---|---|---|---|---|---|---|
| | **HR** | **95% CI** | **HR** | **95% CI** | **HR** | **95% CI** | **HR** | **95% CI** | **HR** | **95% CI** |
| **Weekday of marriage (ref. Saturday)** | | | | | | | | | | |
| Monday | 1.47 | 1.40–1.55 | 1.41 | 1.34–1.49 | 1.38 | 1.31–1.46 | 1.40 | 1.33–1.47 | 1.40 | 1.33–1.47 |
| Tuesday | 1.44 | 1.37–1.51 | 1.37 | 1.31–1.44 | 1.36 | 1.30–1.43 | 1.36 | 1.29–1.42 | 1.36 | 1.29–1.42 |
| Wednesday | 1.35 | 1.29–1.41 | 1.30 | 1.25–1.36 | 1.29 | 1.23–1.35 | 1.30 | 1.24–1.36 | 1.30 | 1.24–1.36 |
| Thursday | 1.27 | 1.22–1.31 | 1.24 | 1.19–1.29 | 1.22 | 1.17–1.27 | 1.22 | 1.17–1.26 | 1.22 | 1.18–1.27 |
| Friday | 1.21 | 1.18–1.25 | 1.19 | 1.16–1.22 | 1.17 | 1.14–1.20 | 1.17 | 1.14–1.21 | 1.18 | 1.15–1.21 |
| Sunday | 1.22 | 1.16–1.29 | 1.18 | 1.12–1.24 | 1.17 | 1.11–1.23 | 1.18 | 1.12–1.24 | 1.18 | 1.12–1.24 |

***Table S18.*** Table of hazard ratios from Cox proportional hazard regression models by period of follow-up for men

| | Monday | | Tuesday | | Wednesday | | Thursday | | Friday | | Sunday | |
|---|---|---|---|---|---|---|---|---|---|---|---|---|
| | **HR** | **95% CI** | **HR** | **95% CI** | **HR** | **95% CI** | **HR** | **95% CI** | **HR** | **95% CI** | **HR** | **95% CI** |
| **Time interval of follow-up** | | | | | | | | | | | | |
| Entire follow-up period | 1.49 | 1.43–1.56 | 1.40 | 1.34–1.46 | 1.34 | 1.29–1.40 | 1.24 | 1.20–1.28 | 1.26 | 1.23–1.28 | 1.15 | 1.10–1.20 |
| 1st–2nd year of marriage | 2.58 | 2.20–3.04 | 2.70 | 2.33–3.13 | 2.51 | 2.17–2.90 | 2.36 | 2.08–2.67 | 1.68 | 1.51–1.88 | 3.10 | 2.55–3.77 |
| 3rd–5th year of marriage | 1.71 | 1.41–2.08 | 1.48 | 1.22–1.80 | 1.17 | 0.96–1.42 | 1.57 | 1.36–1.82 | 1.42 | 1.27–1.59 | 1.36 | 1.05–1.77 |
| 6th–10th year of marriage | 1.67 | 1.44–1.94 | 1.83 | 1.61–2.09 | 1.36 | 1.18–1.56 | 1.34 | 1.19–1.50 | 1.40 | 1.29–1.52 | 0.99 | 0.79–1.23 |
| 11th–20th year of marriage | 1.44 | 1.30–1.59 | 1.39 | 1.27–1.52 | 1.38 | 1.27–1.50 | 1.23 | 1.14–1.32 | 1.31 | 1.24–1.37 | 1.17 | 1.04–1.31 |
| 21st–30th year of marriage | 1.46 | 1.33–1.60 | 1.30 | 1.19–1.42 | 1.37 | 1.27–1.48 | 1.16 | 1.09–1.25 | 1.24 | 1.19–1.30 | 1.12 | 1.02–1.23 |
| 31st–40th year of marriage | 1.36 | 1.24–1.50 | 1.28 | 1.17–1.41 | 1.24 | 1.15–1.35 | 1.15 | 1.08–1.23 | 1.19 | 1.14–1.24 | 1.08 | 0.99–1.18 |
| 41st–50th year of marriage | 1.47 | 1.31–1.64 | 1.23 | 1.09–1.38 | 1.24 | 1.12–1.37 | 1.14 | 1.05–1.24 | 1.19 | 1.13–1.26 | 1.07 | 0.97–1.19 |
| **Follow-up from marriage until** | | | | | | | | | | | | |
| Entire follow-up period | 1.50 | 1.43–1.56 | 1.40 | 1.35–1.46 | 1.34 | 1.29–1.39 | 1.23 | 1.20–1.28 | 1.26 | 1.23–1.28 | 1.15 | 1.10–1.20 |
| 2 years after marriage | 2.58 | 2.19–3.03 | 2.70 | 2.33–3.13 | 2.51 | 2.17–2.89 | 2.36 | 2.08–2.67 | 1.68 | 1.51–1.88 | 3.10 | 2.55–3.77 |
| 5 years after marriage | 2.12 | 1.87–2.40 | 2.06 | 1.84–2.32 | 1.81 | 1.61–2.03 | 1.94 | 1.76–2.13 | 1.53 | 1.41–1.65 | 2.13 | 1.82–2.49 |
| 10 years after marriage | 1.90 | 1.73–2.09 | 1.94 | 1.78–2.12 | 1.59 | 1.46–1.74 | 1.65 | 1.53–1.77 | 1.46 | 1.38–1.54 | 1.54 | 1.36–1.75 |
| 20 years after marriage | 1.64 | 1.53–1.76 | 1.63 | 1.53–1.74 | 1.46 | 1.38–1.56 | 1.41 | 1.33–1.48 | 1.37 | 1.32–1.42 | 1.31 | 1.21–1.43 |
| 30 years after marriage | 1.57 | 1.48–1.65 | 1.50 | 1.42–1.58 | 1.42 | 1.35–1.49 | 1.30 | 1.25–1.36 | 1.31 | 1.27–1.35 | 1.22 | 1.15–1.30 |
| 40 years after marriage | 1.51 | 1.44–1.58 | 1.44 | 1.37–1.50 | 1.37 | 1.31–1.42 | 1.25 | 1.21–1.30 | 1.27 | 1.24–1.30 | 1.17 | 1.11–1.23 |
| 50 years after marriage | 1.50 | 1.43–1.56 | 1.40 | 1.35–1.46 | 1.34 | 1.29–1.39 | 1.23 | 1.20–1.28 | 1.26 | 1.23–1.28 | 1.15 | 1.10–1.20 |
| **Time of entry (follow-up from)** | | | | | | | | | | | | |
| Marriage (entire follow-up) | 1.49 | 1.43–1.56 | 1.40 | 1.34–1.46 | 1.34 | 1.29–1.40 | 1.24 | 1.20–1.28 | 1.26 | 1.23–1.28 | 1.15 | 1.10–1.20 |
| 2 years after marriage | 1.46 | 1.39–1.53 | 1.35 | 1.29–1.41 | 1.30 | 1.25–1.35 | 1.20 | 1.16–1.24 | 1.25 | 1.22–1.27 | 1.10 | 1.05–1.16 |
| 5 years after marriage | 1.45 | 1.38–1.52 | 1.35 | 1.29–1.41 | 1.31 | 1.26–1.36 | 1.18 | 1.14–1.22 | 1.24 | 1.21–1.27 | 1.10 | 1.04–1.15 |
| 10 years after marriage | 1.43 | 1.36–1.50 | 1.30 | 1.24–1.36 | 1.31 | 1.26–1.36 | 1.17 | 1.13–1.21 | 1.23 | 1.20–1.26 | 1.10 | 1.05–1.16 |
| 20 years after marriage | 1.43 | 1.35–1.51 | 1.28 | 1.21–1.35 | 1.29 | 1.23–1.35 | 1.15 | 1.11–1.20 | 1.21 | 1.18–1.24 | 1.09 | 1.03–1.15 |
| 30 years after marriage | 1.41 | 1.31–1.52 | 1.26 | 1.18–1.36 | 1.24 | 1.17–1.32 | 1.15 | 1.09–1.21 | 1.19 | 1.15–1.23 | 1.07 | 1.00–1.15 |
| 40 years after marriage | 1.49 | 1.33–1.66 | 1.23 | 1.10–1.38 | 1.25 | 1.13–1.37 | 1.14 | 1.05–1.24 | 1.18 | 1.12–1.25 | 1.07 | 0.97–1.18 |

***Table S19.*** Table of hazard ratios from Cox proportional hazard regression models by period of follow-up for women

| | Monday | | Tuesday | | Wednesday | | Thursday | | Friday | | Sunday | |
|---|---|---|---|---|---|---|---|---|---|---|---|---|
| | **HR** | **95% CI** | **HR** | **95% CI** | **HR** | **95% CI** | **HR** | **95% CI** | **HR** | **95% CI** | **HR** | **95% CI** |
| **Time interval of follow-up** | | | | | | | | | | | | |
| Entire follow-up period | 1.47 | 1.40–1.55 | 1.44 | 1.37–1.51 | 1.35 | 1.29–1.41 | 1.27 | 1.22–1.31 | 1.21 | 1.18–1.25 | 1.22 | 1.16–1.29 |
| 1st–2nd year of marriage | 3.52 | 2.89–4.28 | 3.22 | 2.67–3.89 | 2.87 | 2.38–3.45 | 2.44 | 2.06–2.89 | 2.05 | 1.79–2.36 | 3.55 | 2.78–4.53 |
| 3rd–5th year of marriage | 1.59 | 1.22–2.09 | 1.39 | 1.07–1.82 | 1.37 | 1.08–1.75 | 1.45 | 1.18–1.77 | 1.32 | 1.13–1.54 | 0.78 | 0.50–1.22 |
| 6th–10th year of marriage | 1.69 | 1.39–2.04 | 1.37 | 1.13–1.67 | 1.32 | 1.10–1.59 | 1.18 | 1.00–1.38 | 1.30 | 1.17–1.46 | 1.32 | 1.04–1.68 |
| 11th–20th year of marriage | 1.43 | 1.27–1.62 | 1.32 | 1.18–1.49 | 1.23 | 1.10–1.38 | 1.33 | 1.21–1.45 | 1.21 | 1.14–1.30 | 1.14 | 0.99–1.32 |
| 21st–30th year of marriage | 1.40 | 1.25–1.55 | 1.31 | 1.18–1.45 | 1.34 | 1.22–1.47 | 1.11 | 1.02–1.20 | 1.21 | 1.15–1.28 | 1.18 | 1.06–1.32 |
| 31st–40th year of marriage | 1.43 | 1.30–1.58 | 1.38 | 1.25–1.52 | 1.31 | 1.20–1.43 | 1.24 | 1.15–1.34 | 1.13 | 1.08–1.20 | 1.24 | 1.13–1.37 |
| 41st–50th year of marriage | 1.29 | 1.16–1.45 | 1.56 | 1.41–1.73 | 1.33 | 1.21–1.46 | 1.28 | 1.18–1.39 | 1.19 | 1.12–1.26 | 1.15 | 1.04–1.27 |
| **Follow-up from marriage until** | | | | | | | | | | | | |
| Entire follow-up period | 1.47 | 1.40–1.55 | 1.44 | 1.37–1.51 | 1.35 | 1.29–1.41 | 1.26 | 1.22–1.31 | 1.21 | 1.18–1.25 | 1.22 | 1.16–1.29 |
| 2 years after marriage | 3.52 | 2.89–4.28 | 3.22 | 2.66–3.89 | 2.86 | 2.38–3.45 | 2.44 | 2.06–2.90 | 2.05 | 1.78–2.36 | 3.55 | 2.78–4.53 |
| 5 years after marriage | 2.49 | 2.13–2.91 | 2.25 | 1.93–2.61 | 2.06 | 1.78–2.38 | 1.90 | 1.67–2.16 | 1.64 | 1.48–1.82 | 2.00 | 1.62–2.47 |
| 10 years after marriage | 2.08 | 1.85–2.35 | 1.81 | 1.60–2.04 | 1.69 | 1.51–1.89 | 1.53 | 1.39–1.69 | 1.46 | 1.36–1.58 | 1.64 | 1.40–1.92 |

| | | | | | | | | | | | | |
|---|---|---|---|---|---|---|---|---|---|---|---|---|
| 20 years after marriage | 1.70 | 1.56–1.85 | 1.52 | 1.40–1.65 | 1.42 | 1.31–1.54 | 1.41 | 1.32–1.50 | 1.31 | 1.25–1.38 | 1.32 | 1.19–1.47 |
| 30 years after marriage | 1.57 | 1.46–1.67 | 1.43 | 1.34–1.52 | 1.38 | 1.30–1.46 | 1.27 | 1.21–1.34 | 1.26 | 1.22–1.31 | 1.25 | 1.16–1.35 |
| 40 years after marriage | 1.52 | 1.44–1.61 | 1.41 | 1.33–1.49 | 1.36 | 1.29–1.42 | 1.26 | 1.21–1.31 | 1.22 | 1.18–1.26 | 1.25 | 1.18–1.33 |
| 50 years after marriage | 1.47 | 1.40–1.55 | 1.44 | 1.37–1.51 | 1.35 | 1.29–1.41 | 1.26 | 1.22–1.31 | 1.21 | 1.18–1.25 | 1.22 | 1.16–1.29 |
| **Time of entry (follow-up from)** | | | | | | | | | | | | |
| Marriage (entire follow-up) | 1.47 | 1.40–1.55 | 1.44 | 1.37–1.51 | 1.35 | 1.29–1.41 | 1.27 | 1.22–1.31 | 1.21 | 1.18–1.25 | 1.22 | 1.16–1.29 |
| 2 years after marriage | 1.42 | 1.35–1.49 | 1.39 | 1.32–1.46 | 1.31 | 1.25–1.37 | 1.23 | 1.19–1.28 | 1.20 | 1.16–1.23 | 1.18 | 1.12–1.24 |
| 5 years after marriage | 1.41 | 1.34–1.49 | 1.39 | 1.32–1.46 | 1.31 | 1.25–1.37 | 1.23 | 1.18–1.28 | 1.19 | 1.16–1.23 | 1.19 | 1.13–1.25 |
| 10 years after marriage | 1.39 | 1.32–1.47 | 1.39 | 1.32–1.46 | 1.31 | 1.25–1.37 | 1.23 | 1.18–1.28 | 1.19 | 1.15–1.22 | 1.18 | 1.12–1.25 |
| 20 years after marriage | 1.38 | 1.30–1.47 | 1.41 | 1.33–1.49 | 1.32 | 1.26–1.40 | 1.21 | 1.15–1.26 | 1.18 | 1.14–1.22 | 1.19 | 1.12–1.26 |
| 30 years after marriage | 1.38 | 1.28–1.49 | 1.46 | 1.36–1.56 | 1.32 | 1.24–1.40 | 1.26 | 1.19–1.33 | 1.16 | 1.12–1.21 | 1.19 | 1.11–1.28 |
| 40 years after marriage | 1.32 | 1.18–1.47 | 1.55 | 1.41–1.72 | 1.32 | 1.21–1.45 | 1.27 | 1.17–1.38 | 1.20 | 1.13–1.27 | 1.14 | 1.04–1.26 |

***Table S20.*** Table of hazard ratios from Cox proportional hazard regression models, stratified by age bracket at time of marriage

| | Monday | | Tuesday | | Wednesday | | Thursday | | Friday | | Sunday | |
|---|---|---|---|---|---|---|---|---|---|---|---|---|
| | **HR** | **95% CI** | **HR** | **95% CI** | **HR** | **95% CI** | **HR** | **95% CI** | **HR** | **95% CI** | **HR** | **95% CI** |
| **Age at marriage** | | | | | | | | | | | | |
| All ages | 1.48 | 1.44–1.53 | 1.42 | 1.37–1.46 | 1.35 | 1.31–1.38 | 1.25 | 1.22–1.28 | 1.24 | 1.22–1.26 | 1.18 | 1.14–1.22 |
| 15–19 | 1.48 | 1.24–1.77 | 1.53 | 1.28–1.83 | 1.57 | 1.36–1.80 | 1.25 | 1.10–1.42 | 1.28 | 1.18–1.38 | 1.05 | 0.90–1.23 |
| 20–24 | 1.61 | 1.52–1.71 | 1.49 | 1.40–1.58 | 1.39 | 1.32–1.46 | 1.24 | 1.18–1.29 | 1.27 | 1.24–1.31 | 1.16 | 1.10–1.23 |
| 25–29 | 1.50 | 1.41–1.59 | 1.47 | 1.39–1.56 | 1.36 | 1.29–1.43 | 1.31 | 1.26–1.37 | 1.26 | 1.22–1.30 | 1.24 | 1.16–1.31 |
| 30–34 | 1.32 | 1.21–1.45 | 1.22 | 1.12–1.33 | 1.25 | 1.16–1.35 | 1.16 | 1.09–1.24 | 1.19 | 1.14–1.25 | 1.03 | 0.93–1.15 |
| 35–39 | 1.35 | 1.21–1.51 | 1.25 | 1.12–1.40 | 1.32 | 1.20–1.46 | 1.19 | 1.09–1.29 | 1.18 | 1.11–1.25 | 1.03 | 0.88–1.21 |
| 40–44 | 1.39 | 1.21–1.60 | 1.30 | 1.15–1.48 | 1.22 | 1.08–1.38 | 1.20 | 1.08–1.33 | 1.12 | 1.03–1.21 | 1.43 | 1.17–1.75 |
| 45+ | 1.46 | 1.32–1.63 | 1.50 | 1.37–1.66 | 1.30 | 1.18–1.43 | 1.26 | 1.15–1.37 | 1.17 | 1.09–1.25 | 1.69 | 1.43–1.99 |

***Table S21.*** Table of hazard ratios from Cox proportional hazard regression models for people where both parents are observed to be born in Denmark

| | Unadjusted analysis (other than through stratification on year of marriage) | | Adjusted for highest attained education at age 30 | | Adjusted for highest attained education and income at age 30 | | Adjusted for highest attained education and income at marriage | | Adjusted for highest attained education at age 30 and income at marriage | |
|---|---|---|---|---|---|---|---|---|---|---|
| | **HR** | **95% CI** | **HR** | **95% CI** | **HR** | **95% CI** | **HR** | **95% CI** | **HR** | **95% CI** |
| **Weekday of marriage (ref. Saturday)** | | | | | | | | | | |
| Monday | 1.50 | 1.43–1.58 | 1.47 | 1.39–1.54 | 1.42 | 1.34–1.49 | 1.44 | 1.37–1.51 | 1.43 | 1.36–1.51 |
| Tuesday | 1.46 | 1.39–1.53 | 1.42 | 1.35–1.49 | 1.38 | 1.32–1.45 | 1.39 | 1.33–1.46 | 1.39 | 1.32–1.45 |
| Wednesday | 1.36 | 1.31–1.43 | 1.33 | 1.27–1.39 | 1.30 | 1.24–1.36 | 1.31 | 1.25–1.37 | 1.30 | 1.25–1.36 |
| Thursday | 1.32 | 1.27–1.36 | 1.29 | 1.24–1.34 | 1.26 | 1.21–1.30 | 1.27 | 1.22–1.32 | 1.27 | 1.22–1.32 |
| Friday | 1.29 | 1.25–1.32 | 1.25 | 1.22–1.28 | 1.23 | 1.19–1.26 | 1.24 | 1.21–1.27 | 1.24 | 1.20–1.27 |
| Sunday | 1.21 | 1.14–1.28 | 1.17 | 1.11–1.24 | 1.14 | 1.07–1.20 | 1.16 | 1.10–1.23 | 1.16 | 1.10–1.22 |

*Number of individuals in the study population: 1,482,055 (see Figure S4)*
